# The Association Between Pollution and Hypertrophic Cardiomyopathy Prevalence

**DOI:** 10.64898/2026.12.04.26369602

**Authors:** Parvin Mohammadiarvejeh, Rui-Sheng Wang, Katarina Zeder, Shitao Fan, Shuo Jim Huang, Anna K. Prohl, Ava Bautista, Benjamin Mancini, Darrell C. Rubin, William M. Oldham, Andriy O. Samokhin, Ian M. Brooks, Colleen M. Ennett, Ethan J. Rowin, Rozalina G. McCoy, Barry J. Maron, Martin S. Maron, Shuo Chen, Bradley A. Maron

**Affiliations:** University of Maryland-Institute for Health Computing, North Bethesda, MD, USA; Division of Academic Health, University of Maryland Medical System, Baltimore, MD, USA; Department of Medicine, Brigham and Women’s Hospital, Boston, MA, USA; Department of Medicine, University of Maryland School of Medicine, Baltimore, MD, USA; Division of Respiratory, Critical Care and Sleep Medicine, University of Maryland School of Medicine, Baltimore, MD, USA; University of Maryland, College Park, MD USA; Division of Cardiovascular Medicine, University of Maryland School of Medicine, Baltimore, MD, USA; Department of Medicine, The Warren Alpert Medical School of Brown University, Providence, RI, USA; Hypertrophic Cardiomyopathy Center at Lahey Hospital & Medical Center, Burlington, MA, USA; Division of Endocrinology, Diabetes, and Nutrition, Department of Medicine, University of Maryland School of Medicine, Baltimore, MD USA

**Keywords:** hypertrophic cardiomyopathy, acquired, prevalence

## Abstract

**Importance:** Hypertrophic cardiomyopathy (HCM) is regarded as a monogenic cardiovascular disease. However, the heterogeneous clinical presentation of HCM suggests that acquired determinants may exist. Exposure to cardiotoxic pollutants is associated with adverse cardiac remodeling and health effects, but has not been studied in HCM.

**Objective:** To determine if environmental exposures associate with HCM occurrence.

**Design:** Retrospective HCM community-based cohort analysis using large language models to extract patient-level data from a state-wide medical system in Maryland (2016-2024). Patient residence and 663 federally-regulated pollution facilities were mapped and a grid spatial point process estimated relative pollution exposure. The pathogenetic relevance of cardiotoxic compounds implicated in HCM was also analyzed by network medicine in a separate cohort of 18 HCM heart specimens.

**Participants:** Eligible adult patients had an HCM diagnosis with an otherwise unexplained left ventricular (LV) thickness of ≥13 mm on echocardiography. All patients meeting these criteria were included in the analysis.

**Main Outcome Measure:** The prevalence of HCM normalized to census tract populations.

**Results:** Patients with HCM (N=884, 61±15 yr; women, 52%; Black or African American, 32%) had LV wall thickness of 18±4 mm and resting LV outflow tract gradient of 32±39 mmHg. Pollution exposure correlated with HCM prevalence (r=0.20, P<0.001, N=757), which was stronger among genotype-negative HCM (r=0.17, P<0.0001, N=191) relative to genotype-positive patients (r=0.07, P=0.005, N=141). Overall, the relative risk of HCM per standard deviation (SD) rise in pollution exposure was 3.16 (95%CI: 1.28-7.78; P=0.013). In a matched-case cohort analysis, each SD rise in exposure increased the odds of HCM by 8% (OR=1.08; 95%CI: 1.0004-1.17, P=0.048), which was greater when restricting the analysis to genotype-negative patients (OR=1.13; 95%CI: 1.03-1.23, P=0.0072). Inorganic nitrate (NO_3_^-^) was an abundant pollutant released from facilities, and estimated exposure to NO_3_^-^ correlated with HCM prevalence (r=0.14, P<0.001). A group of separate myectomy tissue specimens were enriched with NO_3_^-^ signaling pathways (P<0.02) that interacted with 26 HCM genes.

**Conclusions and Relevance:** In this real-world evidence study, we identified a novel association between pollution exposure and HCM prevalence, supported independently by data from HCM tissue. These findings suggest that environmental risk factors associate with the occurrence of HCM.

**Key Points:** *Question:* Does environmental exposure associate with hypertrophic cardiomyopathy (HCM) occurrence?

*Findings:* A novel community-based HCM cohort was assembled from a diverse state-wide medical system in Maryland using large language models. Geospatial analysis and a case-matched cohort analysis demonstrated a correlation between cardiotoxic pollution exposure and HCM prevalence, particularly in patients without a known HCM gene variant. From these epidemiological observations, inorganic nitrate was identified as a highly abundant pollutant. In heart tissue from a separate HCM cohort, network medicine linked the pathogenicity of inorganic nitrate to the genetics of HCM, and inorganic nitrate exposure associated epidemiologically with HCM in Maryland.

*Meaning:* These data establish a novel framework interfacing acquired disease determinants with genetic context to understand HCM occurrence.

---

Hypertrophic cardiomyopathy (HCM) is a relatively common cardiac disease with a heterogeneous clinical presentation and natural history, including treatable risks for arrhythmic sudden death and progressive heart failure but also benign and stable clinical course compatible with normal longevity.^1,2^ Over the prior three decades, HCM has been largely considered a monogenic cardiovascular disease caused by mutations in several genes encoding proteins of the cardiac sarcomere, notably with some families demonstrating classic autosomal dominant inheritance patterns.^3,4^ However, most patients with a clinical diagnosis of HCM do not have identifiable pathogenic sarcomere variants,^5^ raising the persistent likelihood that other genetic (i.e., polygenic variants) and non-genetic variables could influence development of disease.

In experimental animal models, exposure to cardiotoxic pollutants induces phenotypic characteristics seen in HCM clinically.^6^ Population studies have shown an association between pollution and adverse cardiac remodeling in patients with structural heart disease and in otherwise healthy people,^7–9^ and we recently demonstrated that such exposure to polluted air can exacerbate cardiac disease burden acutely in ‘real-world’ settings.^10^ Collectively, these observations led us to hypothesize that exposure to cardiotoxic compounds could associate with HCM prevalence.^11,12^ However, testing this hypothesis requires epidemiological methodologies that are innovative in HCM since most disease-related HCM cohort data are derived from quaternary centers and therefore are subject to referral bias that presents challenges to systematically characterizing the relationship between non-genetic risk factors and HCM.

As an initial step, we utilized the unique state-wide University of Maryland Medical System (UMMS) and developed a customized large language model (LLM) prompt series (a form of artificial intelligence capable of processing human language) to identify and assemble relevant clinical and demographic information on resident HCM patients. The patient’s geographic location within Maryland was used to profile potential exposure of these patients to deleterious chemical compounds transmitted in air, water, or land from established pollution facilities. In addition, a novel network medicine analysis was performed in a separate cohort of HCM myectomy specimens to validate derivative epidemiological observations that suggested polluting cardiotoxic chemicals are important in HCM pathogenesis.

## Methods

An overview of the study design is provided in **Supplemental Figure 1** and an overview of the epidemiological analyses in this study is provided in **Supplemental Table 1**. Additional details of the methods are provided in the on-line only. his study was conducted in accordance with the ethical standards of the Declaration of Helsinki. The study protocol was reviewed and approved by the Institutional Review Board at the University of Maryland (HP-00111406). The requirement for individual informed consent was waived by the Institutional Review Board at the University of Maryland due to the retrospective nature of the study and the use of fully anonymized/de-identified clinical data.

### Selection of HCM Patients

#### UMMS and Electronic Health Record

The resident population of Maryland is diverse across socioeconomic, demographic, and geographic parameters (**Supplemental Table 2**). The UMMS is the largest health system in Maryland, serving approximately 25% of all state residents, operating 12 hospitals and 398 outpatient clinics in 20 of 23 county-level jurisdictions statewide (overall population 6,265,300 in 2025). The entire UMMS is unified by a single Electronic Health Record (EHR) that maintains a database of >2.9 million patients inclusive of approximately ∼2.5 trillion structured and unstructured clinical data elements. The basic methodology for accessing UMMS clinical data for the purpose of outcomes research has been published previously.^10,13^

#### Building the HCM Cohort

To identify patients with HCM, we required that patients were 18 years or older, had *International Classification of Diseases* (ICD)-10 diagnostic code(s) 142.1 and/or 142.2, and LV dimension of 13 mm or greater. The LV dimension was ascertained using a series of custom-designed prompts trained on the GPT-4o LLM that were deployed to harmonize a diverse range of unstructured data into a common format for extraction from the UMMS EHR (2016-2024).

These custom LLM prompts were used to extract key clinical, echocardiographic, and diagnostic variables for patients registered with an established diagnosis of HCM by ICD-10 code, including left ventricular (LV) hypertrophy with ventricular septal thickness at end-diastole, left atrial (LA) transverse dimension, LV ejection fraction (LVEF), resting LV outflow tract gradient, and end-diastolic LV dimension. Additional variables extracted by the LLM from patient encounter notes included family history of HCM, including with sudden cardiac death, genetic testing results, and New York Heart Association functional class (NYHA-FC).

The precision and specificity of the LLM prompts were 100% and 100%, respectively, for LVEF, left atrial dimension, LV outflow tract gradient, and LV end-diastolic dimension, and the F1-score was 100%, 100%, 97.9%, and 98.3% for these echocardiographic parameters, respectively. The complete performance and accuracy metrics on the validation set for the LLMs are presented in **Supplemental Table 3**. The final study cohort included patients with an ICD-10 HCM code and LV thickness of ≥13 mm.

### Estimating exposure to pollution from Toxic Release Inventory facilities

The Environmental Protection Agency (EPA) has identified 663 regulated industrial Toxics Release Inventory facility (i.e., pollution) sites in Maryland reported as emitting potentially toxic chemicals into air, water or land (**Supplemental Table 4**).^14^ We explored the relationship between the EPA sites responsible for pollution release and HCM patients with established Maryland residences mapped at the census tract level, which was accomplished using well-established methodologies that also considered census tract level approaches, as published by Liu and colleagues^15^ and Dominici and colleagues.^16^ The number of facilities within a range of geographic search radii was identified using a grid-spatial point process method that normalized the quantity of chemicals released to the population in each individual census tract, and estimated the relative intensity levels of pollution.^17^ To reduce bias associated with any arbitrary selection of a spatial parameter (i.e., randomly selected search radius from a facility), a Cox process-based spatial model using a radial basis function (RBF) kernel was developed for exposure to pollution sites across Maryland census tracts. Joint optimization of the facility radius and RBF kernel length scale were assessed at increments between 0-40 km. This approach identified optimal values of 35 km and 30 km, respectively, yielding a maximum correlation with HCM prevalence at census tract (r=0.2124). Statistical significance was confirmed through 5000 permutations (**Supplemental Figure 2**).

Next, data on the abundance of compounds emitted from the facilities were compiled between 2010-2023 (complete data from 2024 were not available) **(Supplemental Figure 3A**).^14^ This time frame was selected to represent longitudinal trends in regional pollution release since the acute effects of any exposure are unlikely to induce the complex HCM pathophenotype. To account for the quantities of chemical released in the exposure model, Ordinary Kriging with a spherical variogram was applied to release data during the study period only (2016-2023) to estimate annual exposures at census tract level, then averaged across years, and normalized to evaluate the association between chemical exposure and HCM prevalence. As a control, the relationship between HCM prevalence and particulate matter 2.5 *μ*m (PM2.5) exposure was also assessed as PM2.5 is associated with some cardiopulmonary diseases.^10,18,19^ To estimate PM2.5 exposure, the same modeling approach was applied to data from 2016–2021, as census tract-level data were unavailable for the remaining years. Annual PM2.5 exposure estimates were calculated for each census tract, averaged across the study period, and normalized to evaluate their association with HCM prevalence.

### Matched Case Cohort Analysis

The initial HCM cohort included 884 patients, of whom 757 had valid residential coordinates in Maryland. Among these, 690 HCM patients were successfully matched with at least one control. Potential controls without valid Maryland coordinates were also excluded, leaving two additional HCM patients without an eligible control. After excluding these two patients, 688 HCM patients remained for the 1:1 matched analysis. Each HCM patient was paired with one eligible non-HCM control from the UMMS database based on matching covariates, while minimizing control reuse across pairs.^20–22^ For the case-matched analysis, the covariates included sex, race, ethnicity, systemic hypertension, hyperlipidemia, atherosclerosis, gastroesophageal reflux disease, chest pain, obstructive sleep apnea, obesity, dyspnea, and COVID-19 status. These covariates were matched exactly with the exception of age, which was not required to be identical within each pair. Within the eligible match sets, a maximum of 684 distinct controls could be assigned to the 688 HCM patients. Retaining all 688 HCM patients therefore required four additional control uses. The final analytic dataset comprised 688 matched pairs representing 1,372 unique individuals: 688 HCM patients and 684 non-HCM controls.

To estimate individual-level exposure to pollution facilities, the census tract-level exposure model was extended to the residential coordinates of HCM patients and matched controls. Using the joint optimization of facility neighborhood and RBF kernel scale, exposure scores were calculated directly for both HCM patients and controls based on the number and distance of pollution facilities surrounding each individual.

### Validating Epidemiologic Observations in Myectomy Specimens Using Network Medicine

To substantiate our epidemiological findings, we pursued molecular evidence that cardiotoxic pollutants released from the EPA facilities included in this study are, in fact, involved in the pathobiology of HCM. We analyzed previously established patient-specific protein-protein networks (e.g., interactomes) derived from HCM myectomy specimens.^23^ This dataset includes patient-specific (i.e., personalized) information on functionally relevant signaling pathways and are thereby regarded as pertinent to HCM pathobiology.^24–26^

Briefly, in this regard we obtained basal ventricular septal muscle resected from 18 patients (mean age, 50±13 years) with symptomatic obstructive HCM during the septal myectomy operation performed at Tufts Medical Center (Boston, MA; 2009-2015), as reported previously.^23^ These tissue samples were designated as a validation cohort for the present epidemiologic study, used specifically to develop interactomes from affected tissue (i.e., left ventricle) for each of 18 patients that were also known not to be living in Maryland during the period of the current study. After freezing preservation of the muscle sample, mRNA was extracted and sequenced by bulk RNA-Seq. The transcriptomic data were mapped to the consolidated human interactome and outputs were individualized to each patient, as reported previously.^23^ We next focused on cardiotoxic compounds that emerged from our epidemiological analysis as potentially relevant to HCM. The HCM patient interactomes were analyzed for the enrichment of proteins that interact with the cardiotoxic compounds using the hypergeometric test (see Supplemental methods).

### Statistical Analyses

Continuous data are presented as mean ± SD for normally distributed data; medians (IQR) are used for non-normally distributed data. The Pearson’s correlation test was used to compare the association between toxin exposure and HCM prevalence, normalized to census tract adult populations from the 2020 US Census. Negative Binomial (NB) regression was then used to quantify the continuous association between pollution exposure and HCM prevalence, with effects expressed as relative risk (RR) ratios.^15,16,27^ Because exposure is continuous and the estimated RR depends on the scale and distribution of the exposure, we standardized the exposure and reported the RR as the fold-change in risk per one–standard-deviation (SD) increase of exposure (i.e., RR per SD). As socioeconomic vulnerability is associated with increased cardiovascular disease prevalence,^28^ NB regression analysis was also performed to determine if Social Vulnerability Index (SVI),^29^ and each of the four sub-parameters, were potential confounders to our observations associating pollution exposure to disease prevalence, expressed as incident rate ratio (IRR).

For the matched-case cohort analysis, we used conditional logistic regression stratified by matched pair to estimate exposure odds ratios and 95% confidence intervals.^20–22^ The primary model included individualized exposure scaled by the SD of the full Step 01 unique-patient exposure distribution (108.864073 units). Each record had an analysis weight of 1. Models were fitted by conditional maximum likelihood, and standard errors were calculated using a sandwich covariance estimator clustered by patient ID to account for repeated control contributions. Confidence intervals and two-sided P values were based on Wald inference. The primary analysis was independently reproduced using statsmodels ConditionalLogit version 0.14.6, with numerical agreement with the original implementation.

Sensitivity analyses expressed exposure per IQR and additionally adjusted for age. A genetic sensitivity analysis excluded 130 HCM cases with positive genetic testing results and their corresponding control records, leaving 558 pairs. Cases with negative, pending, or missing genetic results retained their original controls; no rematching was performed. The same exposure scaling and statistical methods were used in this analysis.

For all analyses in this study, P<0.05 was considered statistically significant.

### Data Sharing

The datasets generated during and/or analysed during the current study are available from the corresponding author on reasonable request and under appropriate IRB approval.

## RESULTS

### Sociodemographic profile of the HCM cohort

The final study cohort of N=884 HCM patients represented a cross-section suitable for patient-level ‘real world’ clinical research with minimal referral or selection bias, including 32% of patients that were Black or African American. Patients were mapped across a societal and geographic spectrum including communities not otherwise visible in the literature, identified here by the environment in which they live rather than by location of the expert center to which they were referred and evaluated. Of the 884 patients with a valid address, 687 (78%) were found to reside in urban areas and 115 (19%) in rural areas, while 28% and 27% of patients live in census tracts with poverty rates of 6–12% and >12%, respectively, with an overall SVI of 47±28.

The distance from a patient residence to any UMMS clinical facility was 9.1±10.3 miles (range, 0.1 to 120 miles) and the distance to the highly specialized Center of Excellence in Baltimore City (the sole UMMS center to provide all clinical care options for HCM management) was 20±17 miles (range, 0.4-125 miles). Of these 884 patients, 757 (86%) were residents with a valid address in Maryland at the time of this analysis and 127 had addresses in adjacent states of Pennsylvania, Delaware, Virginia, or West Virginia. The duration of Maryland residence was available for N=588 (78%) patients, i.e., lived in the same census tract when they were diagnosed with HCM for a total of 6.9±4.6 years. Of the 884 HCM patients, 296 (33.5%) received clinical care at the HCM Expert Center in UMMS (Baltimore City).

### HCM Clinical Profile

HCM patients were 63±15 years of age (range 18 to 98; 52% were women) with the following echocardiographic profiles: LV wall thickness (18±4 mm), LV ejection fraction (68±9%), transverse LA dimension (45±0.9 mm), and resting LV outflow gradient (32±39 mmHg). A positive family history of HCM and a family history of sudden cardiac death was identified in 28% (N=220) and 24% (N=159), respectively, of the 792 and 663 patients, respectively, for whom the status of these variables was available. Of the 411 HCM patients with available results from genetic testing, 42% (N=173) had a pathogenic or likely pathogenic HCM variant (**Table 1**).^4^ Symptom burden was described using NYHA-FC in 494 patients, which included 80 (16%) asymptomatic patients (NYHA-FC 1).

**Table 1.** Clinical profile of the HCM cohort.

| **Characteristic** | **N=884** |
|---|---|
| Female (%) | 458 (51.8) |
| Age (yr) | 60.7 (15.0) |
| BMI (kg/m<sup>2</sup>) | 31.2 (6.9) |
| **Demographics** |  |
| White | 558 (63.1) |
| Black or African American | 280 (31.7) |
| Hispanic/Latino | 13 (1.5) |
| **Echocardiographic Parameters** |  |
| LV dimension (cm) | 1.8 (0.4) |
| LVEF (%) | 68.4 (8.8) |
| LA (cm) | 4.5 (0.9) |
| LVOT gradient (mmHg) at rest | 32.1 (38.9) |
| LVEDD (cm) | 4.7 (0.7) |
| **HCM Clinical Parameters** |  |
| HCM Family history* | 220 (27.8) |
| Sudden cardiac death family history** | 159 (24.3) |
| Positive genetic test for “HCM gene”*** | 173 (42.1) |
| Negative genetic test for “HCM gene”*** | 236 (57.4) |
| NYHA-FC<sup>#</sup> |  |
| I/II | 283 (57.3) |
| III/IV | 201 (42.7) |
| **Co-morbidities** |  |
| Essential hypertension | 541 (61.2) |
| Atherosclerosis | 229 (25.9) |
| Chest pain | 237 (26.8) |
| OSA | 148 (16.7) |
| Dyspnea | 226 (25.6) |
| **Medications Classes** |  |
| Antiarrhythmics | 165 (18.7) |
| Anticoagulants | 70 (7.9) |
| Beta-blocker | 684 (77.4) |
| Calcium channel blockers | 460 (52.0) |
| Diuretic | 124 (14.0) |
| **HCM-specific Medications** |  |
| Disopyramide | 46 (5.2) |
| Mavacamten | 16 (1.8) |

Continuous data are presented as mean (SD) and categorical data are presented as N (%). BMI, body mass index; LV dimension (N=884); LVEF, left ventricular ejection fraction (N=884); LA, left atrial dimension (N=852); LVOT, left ventricular outflow tract (N=747); LVEDD, left ventricular end-diastolic dimension (N=863). \*N=792 patients had data available for this variable; \*\*N=653 patients had data available for this variable; \*\*\*N=411 patients had data available for this variable including pending result in N=2; <sup>#</sup>NYHA-FC, New York Heart Association-Functional Class, N=494 patients had data available for this variable; OSA, obstructive sleep apnea.

### Pollution Release vs. HCM

Among the 663 pollution facilities in Maryland, the most common release modalities were: stack air (54±21%), land (29±25%), fugitive air (9±5%), and water (8±6%) (**Supplemental Figure 3A**). The total on-site quantity of chemical release for facilities across Maryland between 2010-2023 is shown in **Supplemental Figure 3B**. We next analyzed the proximity of each facility to the 757 Maryland-HCM patient-residents. **Figure 1** depicts a map overlaying these two datasets showing numerous pollution dense regions closely associated geographically with large numbers of HCM patients presumably exposed to pollutants, most prominently in Washington, Frederick, Anne Arundel and Baltimore counties, as well as Baltimore City (**Supplemental Figure 4**).

**Figure 1.**
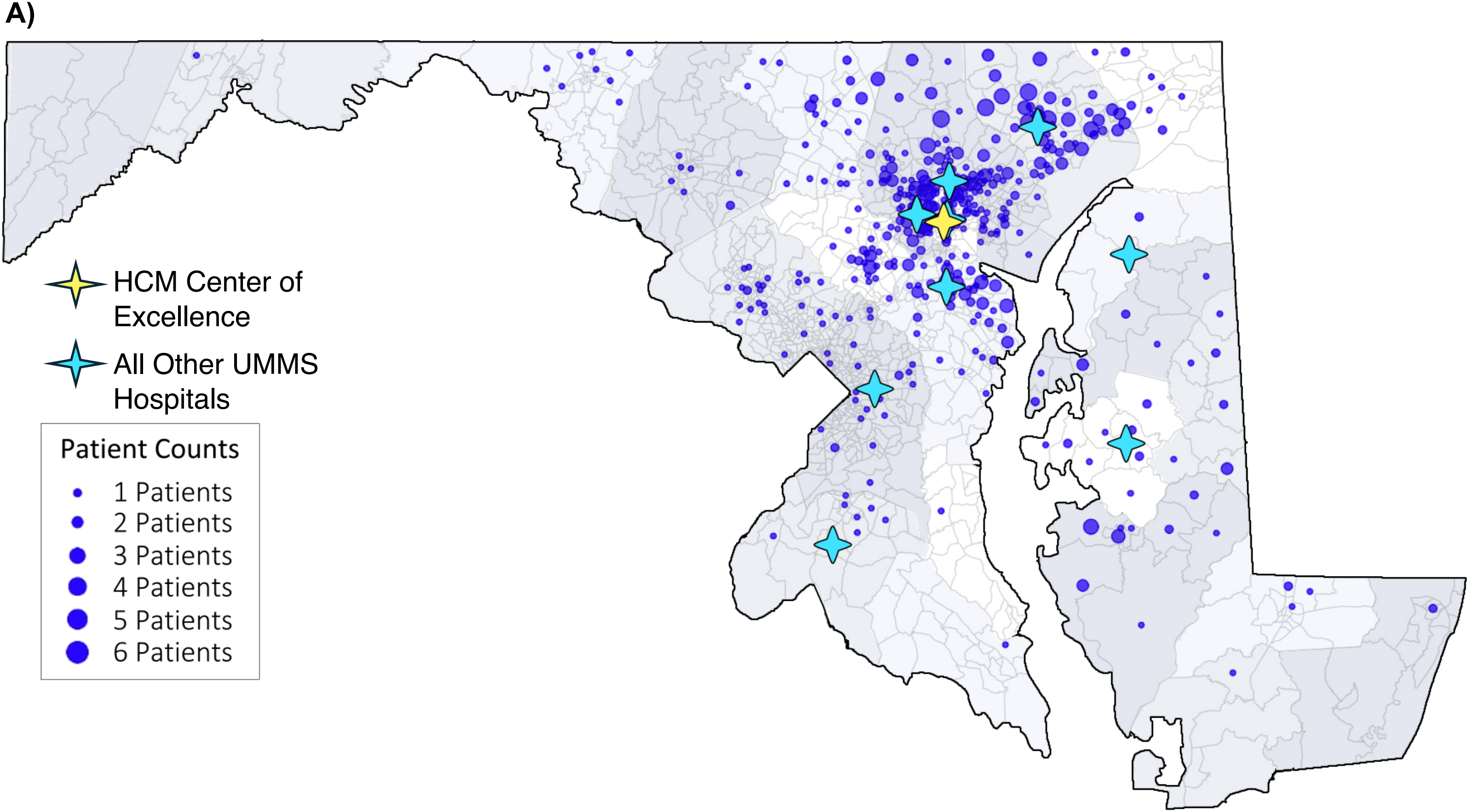
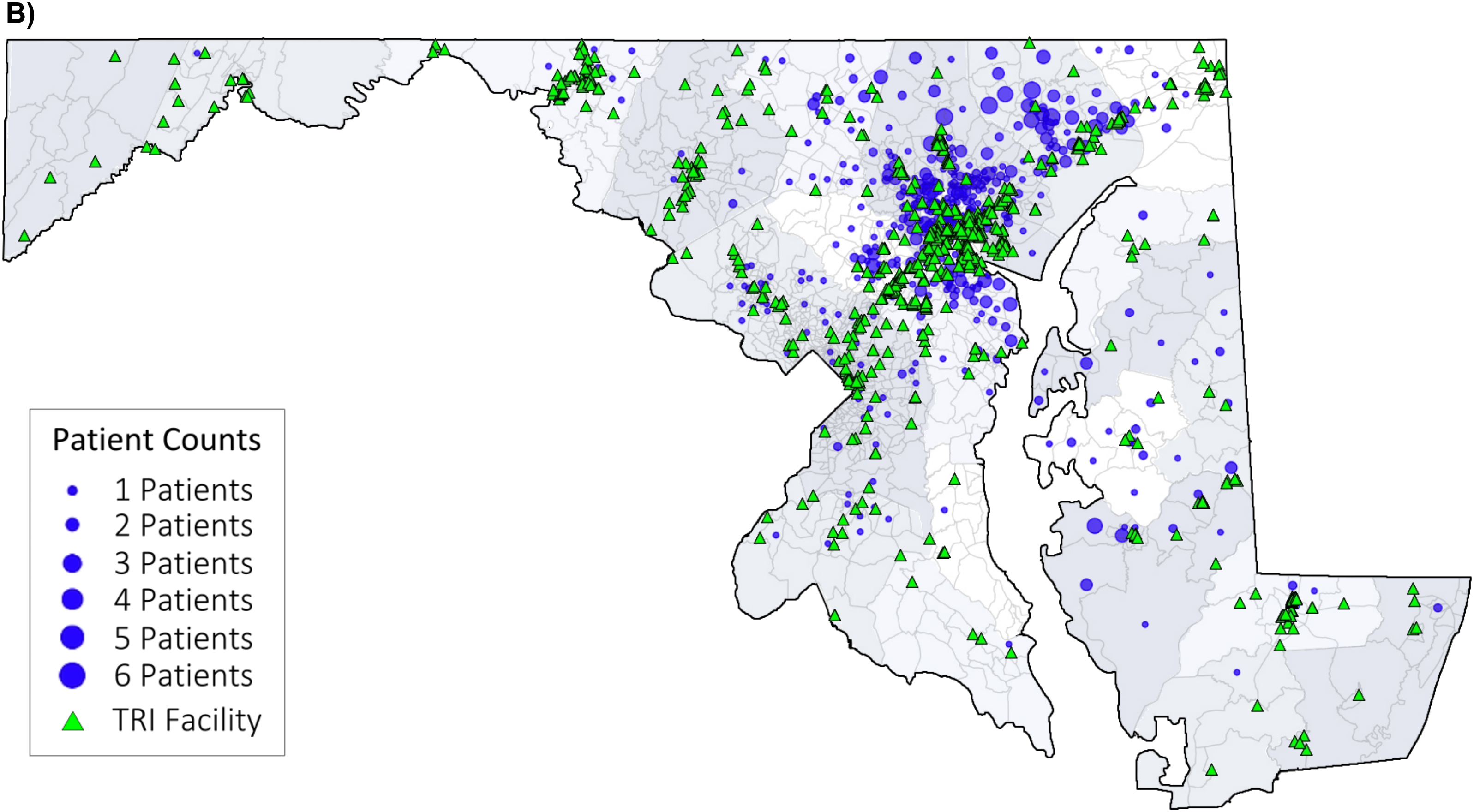
The association between location of pollution facilities and HCM patients. **(A)** Patients in the University of Maryland Medical System with HCM (n=757) and **(B)** geographic overlap between HCM patients with Toxic Release Inventory pollution facilities (n=663) known to emit cardiotoxic chemicals were standardized to census tract populations in Maryland.

There was a positive correlation between HCM prevalence normalized to census tract adult population and pollution sites exposure (r=0.20; P<0.001, N=757), which was supported further by NB regression which that demonstrated that when accounting for chemical release per facility, the relative risk of HCM increased by 3.16-fold for each SD increase in pollution exposure (RR per SD=3.16 [CI: 1.28, 7.78]; P=0.013). Consistent with other reports on the frequency of genetic testing in HCM,^5^ in this study genetic testing was documented in 43.9% (N=332) HCM patients, which included N=191 and N=141 patients that were classified as genotype-negative and genotype-positive for an HCM-causing variant, respectively. We observed that the association between exposure and HCM prevalence that was greater among HCM genotype-negative (r=0.17, P<0.0001) than was observed relative to HCM genotype-positive patients (r=0.07, P=0.005).

In a series of additional sensitivity analyses, we correlated facility-released pollution exposure with the prevalence of adult polycystic kidney disease (APKD) (N=766) and sickle cell disease (N=2091), which are cardiovascular conditions that follow a highly penetrant autosomal dominant and autosomal recessive inheritance pattern, respectively,^30,31^ and cystic fibrosis (CF) (N=221) as a genetic^32^ non-cardiovascular disease control. However, a significant association was not observed between pollution exposure and any of these diseases (**Supplemental Table 5**). Furthermore, a significant association was not observed between PM2.5 exposure, included here as a comparator environmental pollutant control, and HCM prevalence normalized to the census tract adult population (r=0.049, P=0.06).

Social vulnerability disparities associate with exposure to environmental conditions that can affect cardiovascular health unfavorably. Therefore, we next performed sensitivity analyses exploring the possibility that social vulnerability influenced the association between exposure and HCM prevalence. NB regression demonstrated a significant association between pollution exposure and HCM prevalence in the unadjusted model (RR=3.16 [CI: 1.28, 7.78]; P=0.013), which remained significant after adjustment for socioeconomic status (RR=3.26 [CI: 1.32, 8.04]; P=0.010), household characteristics (RR=3.18 [CI: 1.29, 7.85]; P=0.012), housing type and transportation (RR=3.26 [CI: 1.32, 8.07]; P=0.010), and overall SVI (RR=3.25 [CI: 1.32, 7.99]; P=0.010). Among all the SVI, socioeconomic status (P=0.147), household characteristics (P=0.926), housing type and transportation (P=0.466), and overall SVI (P=0.144) were not significantly associated with HCM prevalence. These findings suggest that the positive association between pollution exposure and HCM prevalence remained consistent after adjustment for SVI measures.

### Case-Matched Cohort Analysis

To reduce selection bias and potential confounders in our analyses suggesting that pollution exposure is associated with HCM prevalence, we next performed a case-matched control analysis. A total of 688 HCM and non-HCM matched pairs were identified from the UMMS Electronic Health Record (**Supplemental Figure 5**). The HCM patients and matched observations are shown in **Supplemental Table 6** and the demographic data for each group are shown in **Supplemental Table 7**. The distribution of age and pollution exposure for the HCM patients and non-HCM controls is shown in **Supplemental Figure 6**. Each SD rise in exposure increased the odds of HCM by 8% (OR=1.08 [CI: 1.00-1.17], P=0.048), which increased to 13% when including only genotype-negative patients (OR=1.13 [CI: 1.03-1.23], P=0.0072). Directionally similar findings were observed when alternative statistical approaches were used to determine the range of exposure (**Table 2**).

**Table 2.**
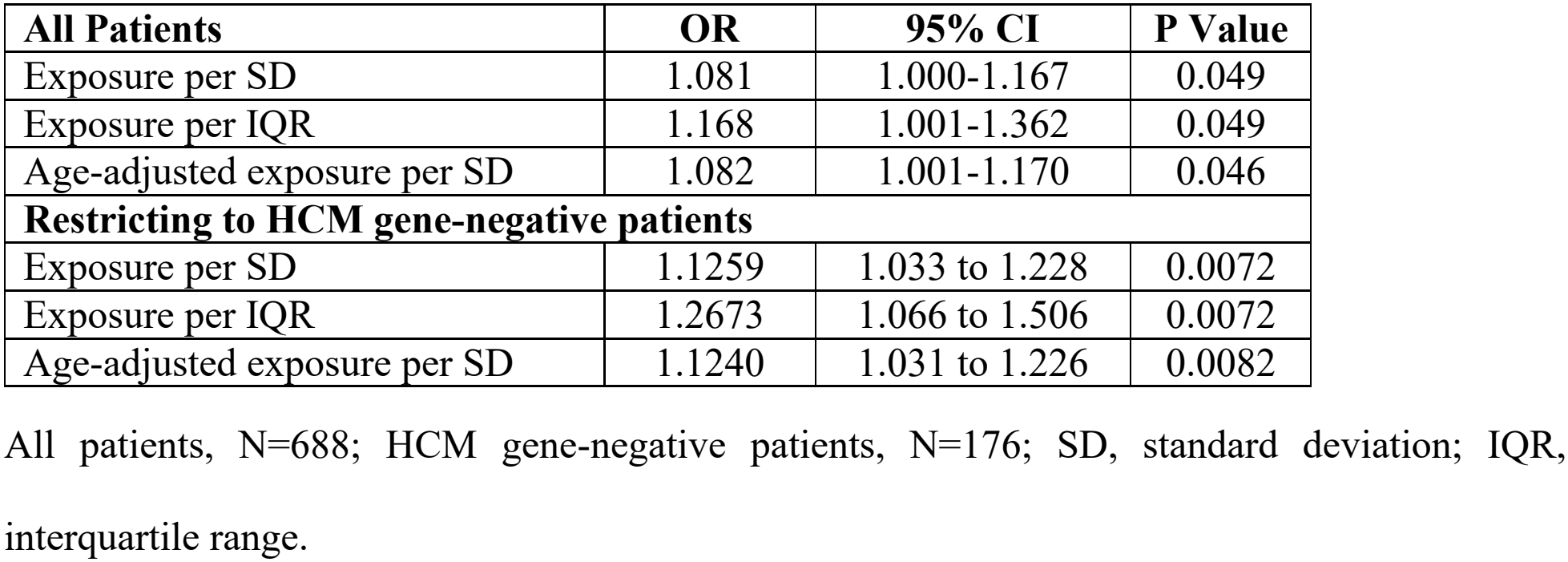
The odd-ratio for an HCM diagnosis per rise in exposure increment in the matched-case control analysis.

| **All Patients** | **OR** | **95% CI** | **P Value** |
|---|---|---|---|
| Exposure per SD | 1.081 | 1.000-1.167 | 0.049 |
| Exposure per IQR | 1.168 | 1.001-1.362 | 0.049 |
| Age-adjusted exposure per SD | 1.082 | 1.001-1.170 | 0.046 |
| **Restricting to HCM gene-negative patients** |  |  |  |
| Exposure per SD | 1.1259 | 1.033 to 1.228 | 0.0072 |
| Exposure per IQR | 1.2673 | 1.066 to 1.506 | 0.0072 |
| Age-adjusted exposure per SD | 1.1240 | 1.031 to 1.226 | 0.0082 |

All patients, N=688; HCM gene-negative patients, N=176; SD, standard deviation; IQR, interquartile range.

### Toxic Compounds and HCM Pathobiology

We next investigated the biological plausibility of our data that suggest exposure to cardiotoxic compounds is associated with HCM prevalence. Data from the EPA were used to determine that hydrochloric acid (12,539,960 pounds), sulfuric acid (11,535,211 pounds) and inorganic nitrate (6,913,261 pounds) were the most abundant chemicals released from the toxic facilities in this study between 2010-2023, together accounting for 42% of all compounds from Maryland sites.

Next, a list of proteins known to interact with hydrochloric acid, sulfuric acid, and inorganic nitrate was compiled (**Supplemental Table 8**). We next focus on the 18 HCM interactomes that were generated from myectomy specimens isolated from a separate cohort of HCM patients. The interactomes are patient-specific molecular wiring maps that include information on the pathobiology of HCM, individualized to each patient. We did not observe that any of the HCM interactomes were enriched significantly with sulfuric acid- or hydrochloric acid-interacting proteins. However, all 18 HCM patient interactomes were enriched significantly with proteins that interact with inorganic nitrates (P<0.001) (**Figure 2A and Supplemental Figure 7**), suggesting that proteins regulated by inorganic nitrates are important in the pathobiology of HCM. In support of this, we observed that JAK2,^34^ PSMD8,^35^ and INSR,^36^ which have been implicated previously in HCM, were identified as inorganic nitrate-interacting proteins in all 18 interactomes (**Supplemental Table 9**). Further, we mapped inorganic nitrate signaling pathways to a curated collection 350,950 validated human protein-protein interactions and observed interaction with 26 HCM-causing genes,^37^ indicating that interconnectivity exists between nitrate signaling pathways and established HCM genetic risk factors (**Figure 2B**).

**Figure 2.**
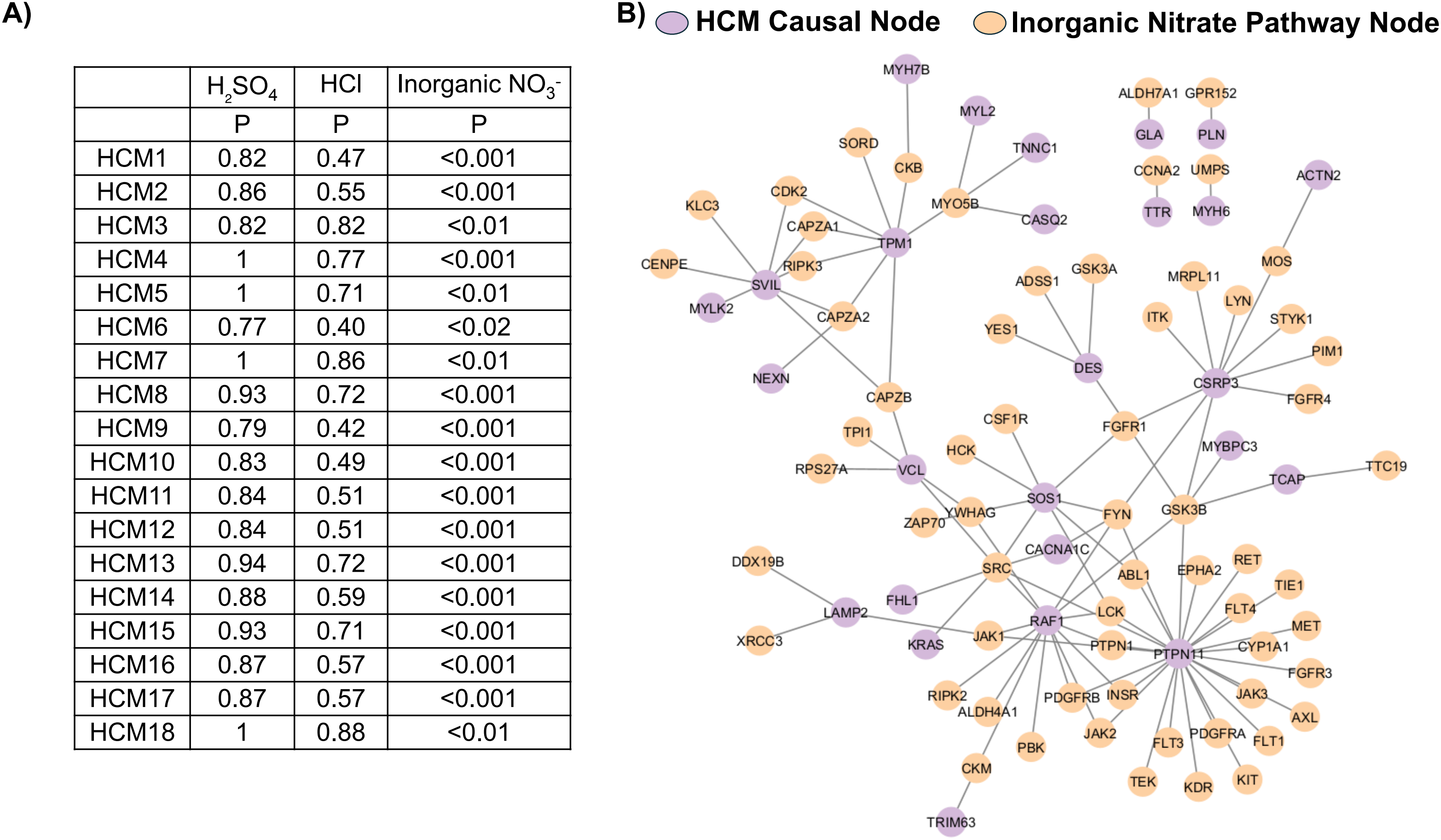
Network medicine demonstrates that genetic and inorganic nitrate pathways converge in the pathobiology of HCM. **(A)** We analyzed 18 personalized interactomes that were derived from a validation cohort of HCM hearts for enrichment of proteins that interact with the three cardiotoxic compounds emitted from toxic release inventory facilities in Maryland in greatest abundance during the study period: hydrochloric acid (HCl), sulfuric acid (H_2_SO_4_), and inorganic nitrate (NO_3_^-^). Of these, only enrichment of NO_3_^-^ interacting proteins was observed in any of the HCM interactomes, and included all patients (N=18). The individualized interactome data are from ref. 11 (**B**) Proteins (orange nodes) that interact with NO_3_^-^ were mapped to the human interactome and edges that involve the protein product of HCM-causing genes (purple nodes) are presented. These data show an HCM pathogenetic program in which nitrate (acquired) pathways converge with genes already known to be relevant in HCM.

### Inorganic nitrate and HCM Prevalence in Maryland

Using the primary patient cohort in Maryland we aimed to validate epidemiologically our observations in HCM heart tissue that suggested inorganic nitrate is relevant to HCM. Estimated nitrate exposure was calculated based on the average quantity of nitrate released from Maryland pollution facilities between 2016-2023. Using the grid-spatial point process method, we observed a positive correlation between estimated nitrate exposure and HCM prevalence normalized to the census tract level (r=0.135, P<0.0001) (**Supplemental Figure 8**).

## DISCUSSION

For over 4 decades HCM has been considered inherited as an autosomal dominant trait in selected families related to a small number of individual sarcomere mutations, although polygenic risk has also been identified recently as having a role in HCM.^38,39^ However, genetic factors do not appear obligatory for an HCM diagnosis or to understand disease etiology.^3,5,12,23,40^ For example, the vast majority of clinically diagnosed HCM patients do not have a pathogenic HCM-causing mutation. In HCM, non-familial inheritance patterns are common; many of the clinical and morphologic disease features are not expressed by sarcomere protein markers; and phenotypic expression varies widely among first degree relatives with identical genotypes.^12,41^ Therefore, although long under-studied, such recognition suggests, similar to many other cardiovascular diseases, that acquired determinants (including environmental factors) may have a role in the etiology of HCM or could even be partly responsible for the clinical course of the disease.

We have observed that the prevalence of HCM was increased in association with exposure to cardiotoxic pollutants in a statewide cohort across Maryland and that this risk exceeded by 3-fold the likelihood of this disease in geographic areas characterized by minimal or no pollution exposure. Findings from our case-matched cohort analysis, an approach that minimizes bias and residual confounding, further supported these observations. Indeed, strength of the exposure associations in HCM were comparable to observations on the relation of chronic exposure to heavy metal compounds (e.g., lead, cadmium) and other cardiovascular diseases, such as coronary atherosclerosis^42,43^ In contrast, the prevalence of sickle cell disease or APKD, also regarded as genetic cardiovascular diseases, was not influenced by cardiotoxic pollutant exposure in this study. Collectively, these findings imply a unique susceptibility profile for developing HCM that involves environmental exposures.

Notably, the association between exposure and HCM occurrence was evident even though the study cohort included a sizeable subgroup of patients known to express an HCM-causing gene variant. In an effort to potentially link our epidemiologic-environmental observations to the genetics of HCM, we stratified the analysis by HCM genotype. Although the relationship between exposure and HCM occurrence was significant in HCM genotype-positive patients, this association was much stronger among HCM genotype-negative patients. This evidence supports the principle that the etiology of HCM is not always genetically determined. Conversely, these data suggest that the absence of an environmental exposure could be a clue for understanding the observation that some genotype-positive HCM patients do not develop the disease clinically.

Our epidemiological analysis led us to explore the biological plausibility of pollution exposure and HCM prevalence, focusing on inorganic nitrates (which are also present in commercial fertilizer, gunpowder, and some preserved foods).^44^ In humans, inorganic nitrate regulates protein stability during stress responses, particularly under pathogenic conditions such as inflammation, which is an endophenotype implicated in HCM previously.^23,45,46^ Prior *in vitro* work has shown that nitrate interacts with key HCM proteins including MYH7,^47,48^ PTPN11,^49,50^ KRAS^51,52^ and Receptor Tyrosine Kinase-Like Orphan Receptor 2 (ROR2).^53,54^ However, information on the relevance of nitrate signaling in HCM patients is lacking. Using a personalized network medicine strategy that included the direct analysis of LV muscle resected at myectomy from HCM patients, we observed that proteins that interact with nitrates are relevant to the molecular profile of HCM. This was observed for proteins coded by numerous HCM-causing genes but also JAK2, Src, and creatine kinase that drive key HCM endophenotypes such as hypertrophic signaling, fibrosis, and dysregulated cardiomyocyte bioenergetics, respectively.^34,55–56^ Overall, these findings showed the interaction of nitrate signaling pathways with HCM genes in myectomy samples, a finding that notably did not require the presence of a pathogenetic HCM variant.

We also undertook an independent bioinformatics strategy that leverages a vast curated collection of functionally relevant, experimentally validated protein-protein interactions.^23,57^ This approach allowed us to focus on molecular pathways that are believed pathobiologically relevant to diseases,^58^ including HCM.^23^ This analysis demonstrated a series of functional interactions between HCM genes and pathways associated with inorganic nitrate signaling, and therefore implicates for the first time a relationship between genetic context and the potential biological effects of an acquired disease driver that is relevant to HCM epidemiology. Taking the observations together with our data on the association between HCM occurrence and pollution exposure, the framework of a contemporary HCM pathobiology paradigm emerges: environmental regulation of HCM genes (independent of germline genetic profile).

Our approach to cohort-building was novel in HCM but necessary to systematically analyze an association between environmental exposure and disease prevalence. The capacity to define HCM epidemiology in this way was not previously possible and required the use of artificial intelligence approaches (specifically, LLMs), and therefore was a key feature of this initiative. By establishing HCM epidemiology based on patient geography, the study cohort differs demographically from virtually all prior patient populations describing this disease,^58^ which have relied largely on nuanced patient referral to HCM Centers of Excellence^59^ and therefore have included largely white patients from socioeconomic advantaged areas,^60,61^ whereas the population in the current study is heterogenous geographically and racially with a sizeable proportion of patients in lower socioeconomic strata.

Data from this study suggest that pollution exposure is associated with the occurrence of HCM, but this does not signify causality or that pollution affects the clinical course of patients. Although PM2.5 was not significantly associated with HCM prevalence in this study, numerous other pollutants such NO₂ and polycyclic aromatic hydrocarbons that have been reported to increase cardiovascular disease burden,^10^ were not assessed in this study and, thus, several environmental residual confounders exist but could not be assessed here. Our findings imply that nitrate signaling pathways affect HCM-causing genes, but it is also possible that HCM-causing genes affect cardiac phenotype by signaling through proteins that are affected by exogenous nitrate exposure. Further mechanistic data are needed to clarify the interaction between nitrate signaling pathways and HCM-causing genes. Our LLM-based approach to HCM cohort assembly included manual validation; however, it is possible that misdiagnosis or misclassification occurred in a small number of patients.

In conclusion, we utilized a ‘real world’ study design, outside the confines that define the traditional referral pattern of HCM research, to draw a geographic association between HCM patients living in Maryland and their exposure to cardiotoxic chemicals, supported by a network medicine analysis from heart tissue that links these epidemiologic-environmental observations to the genetics of HCM. The observed association between HCM patients and cardiotoxic pollution raised suspicion of a previously unrecognized environmental medical risk factor for HCM prevalence. These observations support further scientific investigations to determine if a direct cause-effect relationship exists between pollution and HCM prevalence (and phenotype). For over 40 years, HCM has been regarded as a monogenic cardiovascular disease and these data represent a first step toward re-directing our focus on acquired risk factors which may be under-recognized contributors to HCM occurrence.

## Acknowledgements

The authors wish to acknowledge the efforts of Pratima Kshetry and Abhishek Koya in assembling the database used in this study, and Dr. Matthew Steinhauser for his close and careful review of the manuscript text. We also thank Olivia Mercurio for her expert graphical design of Figure 1.

## Author contributions

*Conceptualization*: B.A.M., C.M.E., P.M., M.S.M., B.J.M.

*Data curation*: P.M., R-S.W, K.Z., S.F., A.B., B.M., S.C.

*Formal analysis*: P.M., R.W, K.Z., S.F., A.B., B.M., S.C.

*Funding acquisition*: B.A.M., I.M.B.

*Investigation*: B.A.M., P.M., K.Z., A.K.P., W.M.O., E.J.W., R.G.M., A.O.S.

*Methodology*: P.M., R-S.W., K.Z., A.B., A.O.S., R.G.M., S.C.

*Project administration*: B.A.M., P.M., S.C., I.M.B.

*Resources*: B.A.M., I.M.B.

*Software*: P.M., B.A.M., I.M.B.

*Supervision*: B.A.M.

*Writing-original draft*: B.A.M., S.C., M.S.M., B.J.M., R.G.M., E.J.W., C.M.E., A.O.S., W.M.O., D.C.R., A.K.P., S.J.H., K.Z., R-S.W., P.M.

*Writing-review and editing*: B.A.M., S.C., M.S.M., B.J.M., R.G.M., E.J.W., C.M.E., A.O.S., W.M.O., D.C.R., A.K.P., S.J.H., K.Z., R-S.W., P.M.

## Competing Interests

The University of Maryland-Institute for Health Computing is supported by funding from Montgomery County, Maryland and The University of Maryland Strategic Partnership: MPowering the State, a formal collaboration between the University of Maryland, College Park, the University of Maryland, Baltimore, and the University of Maryland Medical System.

## Notes

### Competing Interest Statement

The authors have declared no competing interest.

### Author Declarations

The study was approved by the University of Maryland Institutional Review Board and requirement for informed consent was waived.

