## Supplementary Figures for "The Association Between Pollution and Hypertrophic Cardiomyopathy Prevalence"

### Slide 1
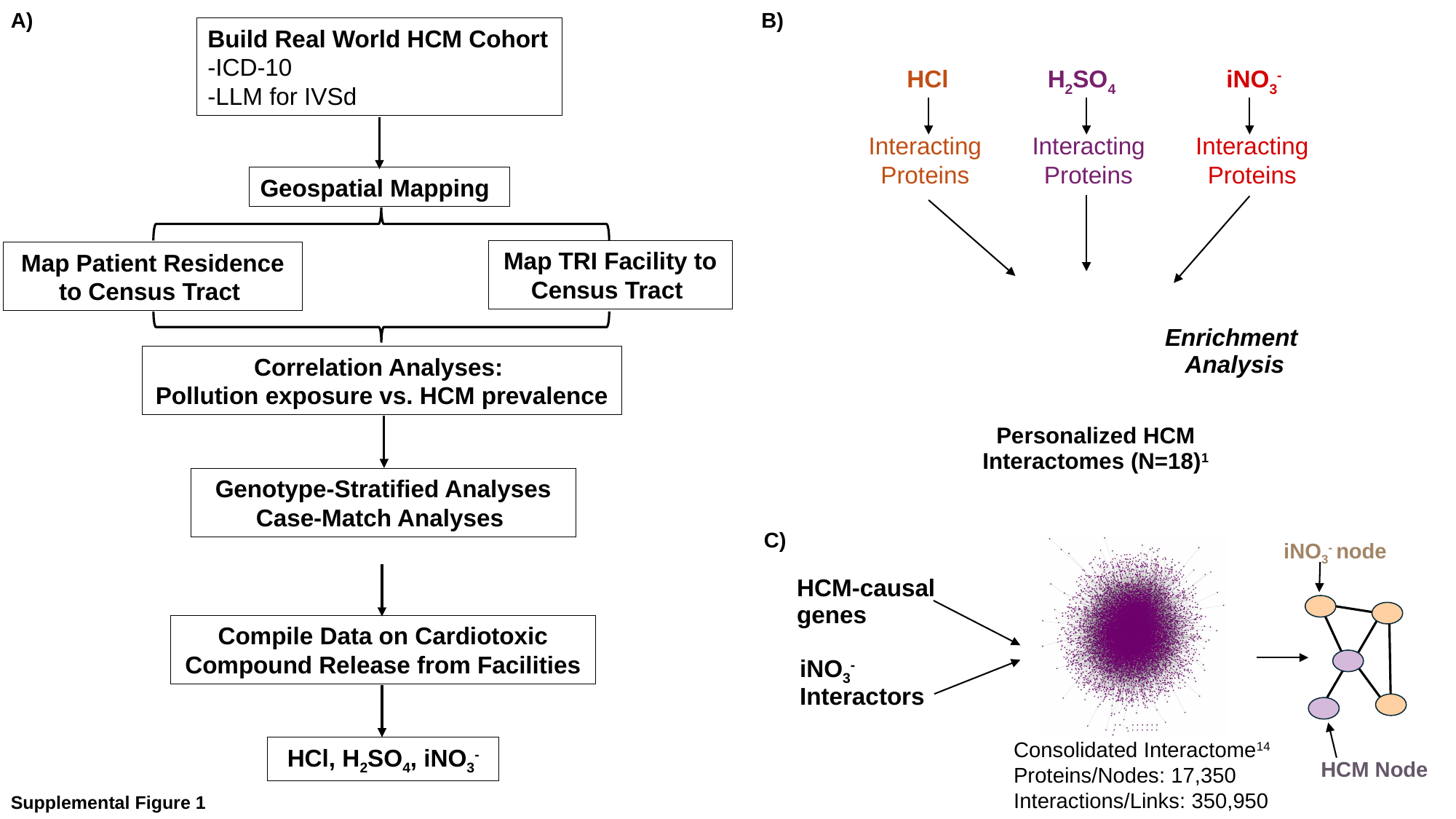

A)
B)
Build Real World HCM Cohort
-ICD-10
-LLM for IVSd
HCl
H_2_SO_4_
iNO_3_^-^
Interacting Proteins
Interacting Proteins
Interacting Proteins
Geospatial Mapping
Map TRI Facility to Census Tract
Map Patient Residence to Census Tract
Enrichment
Analysis
Correlation Analyses:
Pollution exposure vs. HCM prevalence
Personalized HCM Interactomes (N=18)^1^
Genotype-Stratified Analyses
Case-Match Analyses
C)
iNO_3_^-^ node
HCM-causal genes
Compile Data on Cardiotoxic Compound Release from Facilities
iNO_3_^-^
Interactors
Consolidated Interactome^14^
Proteins/Nodes: 17,350
Interactions/Links: 350,950
HCl, H_2_SO_4_, iNO_3_^-^
HCM Node
Supplemental Figure 1

### Slide 2
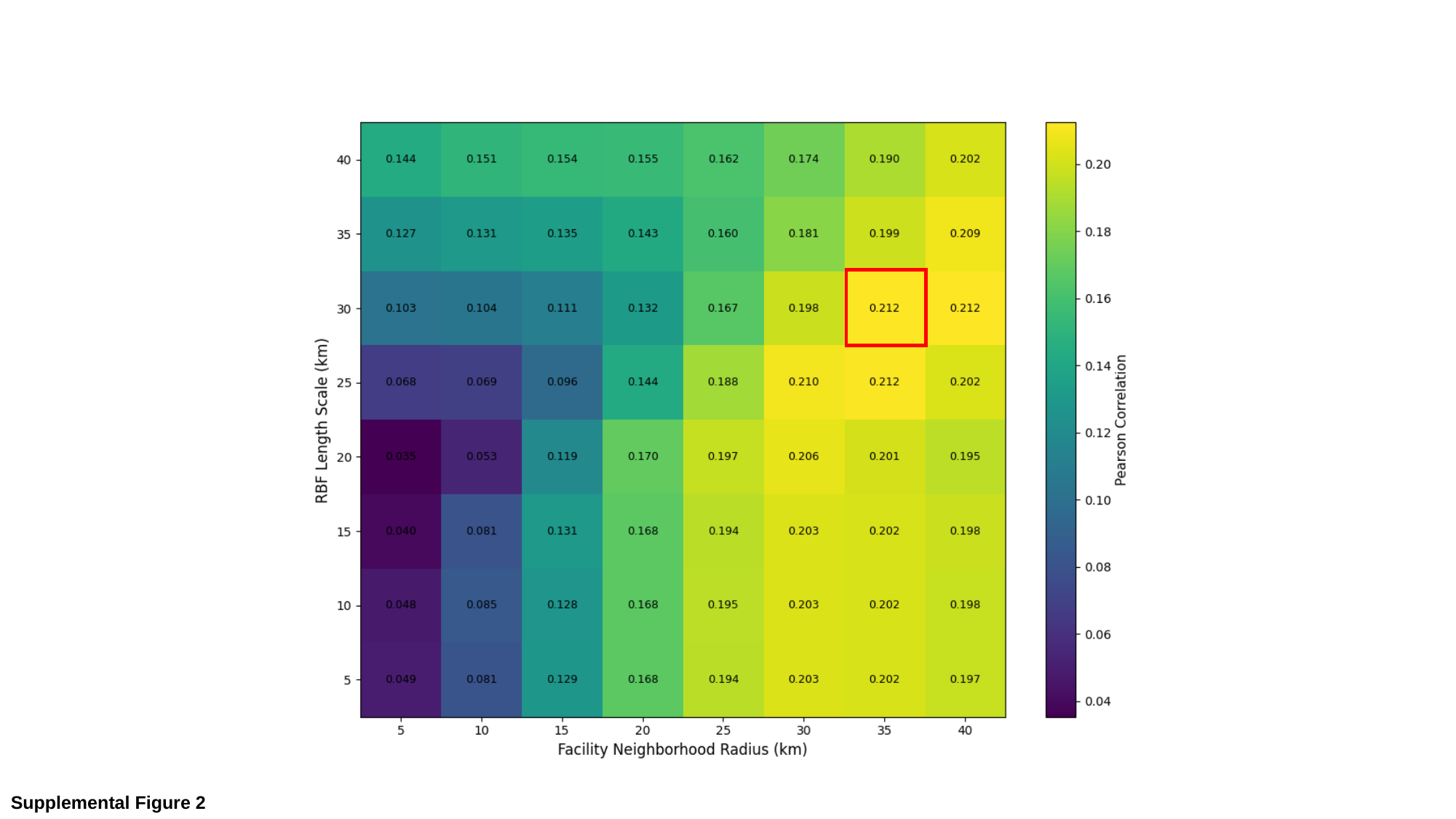

Supplemental Figure 2

### Slide 3
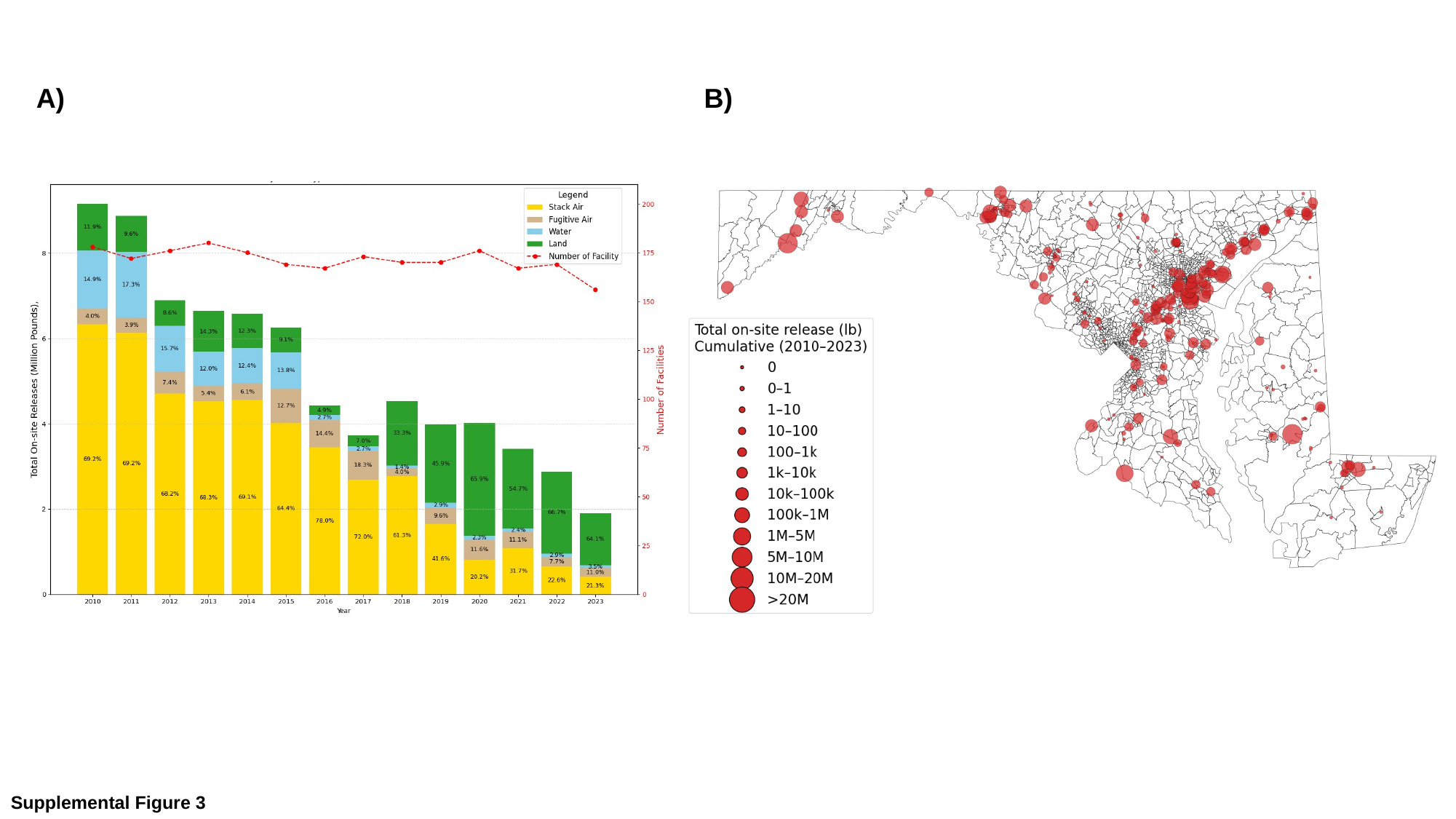

A)
B)
Supplemental Figure 3

### Slide 4
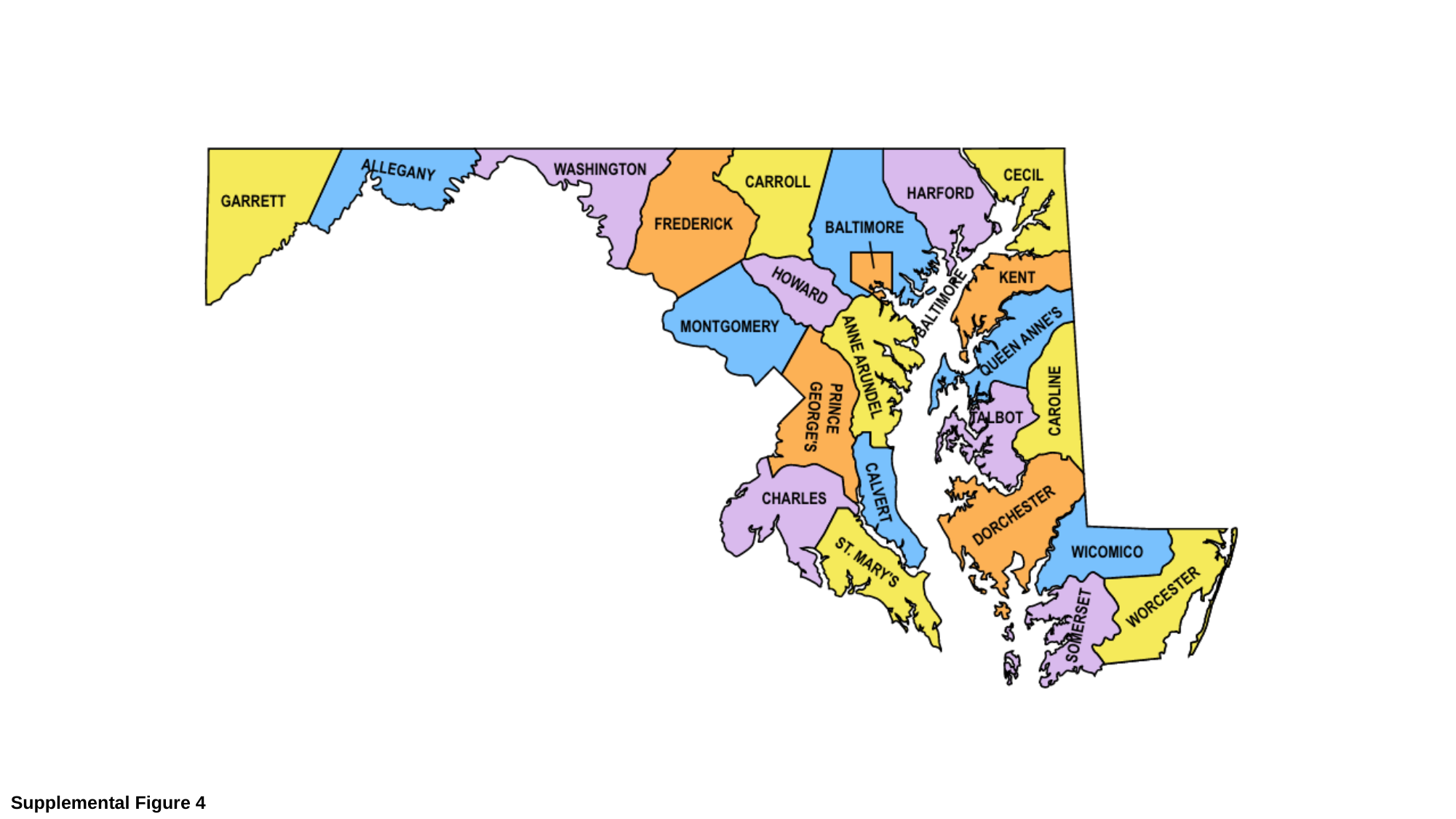

Supplemental Figure 4

### Slide 5
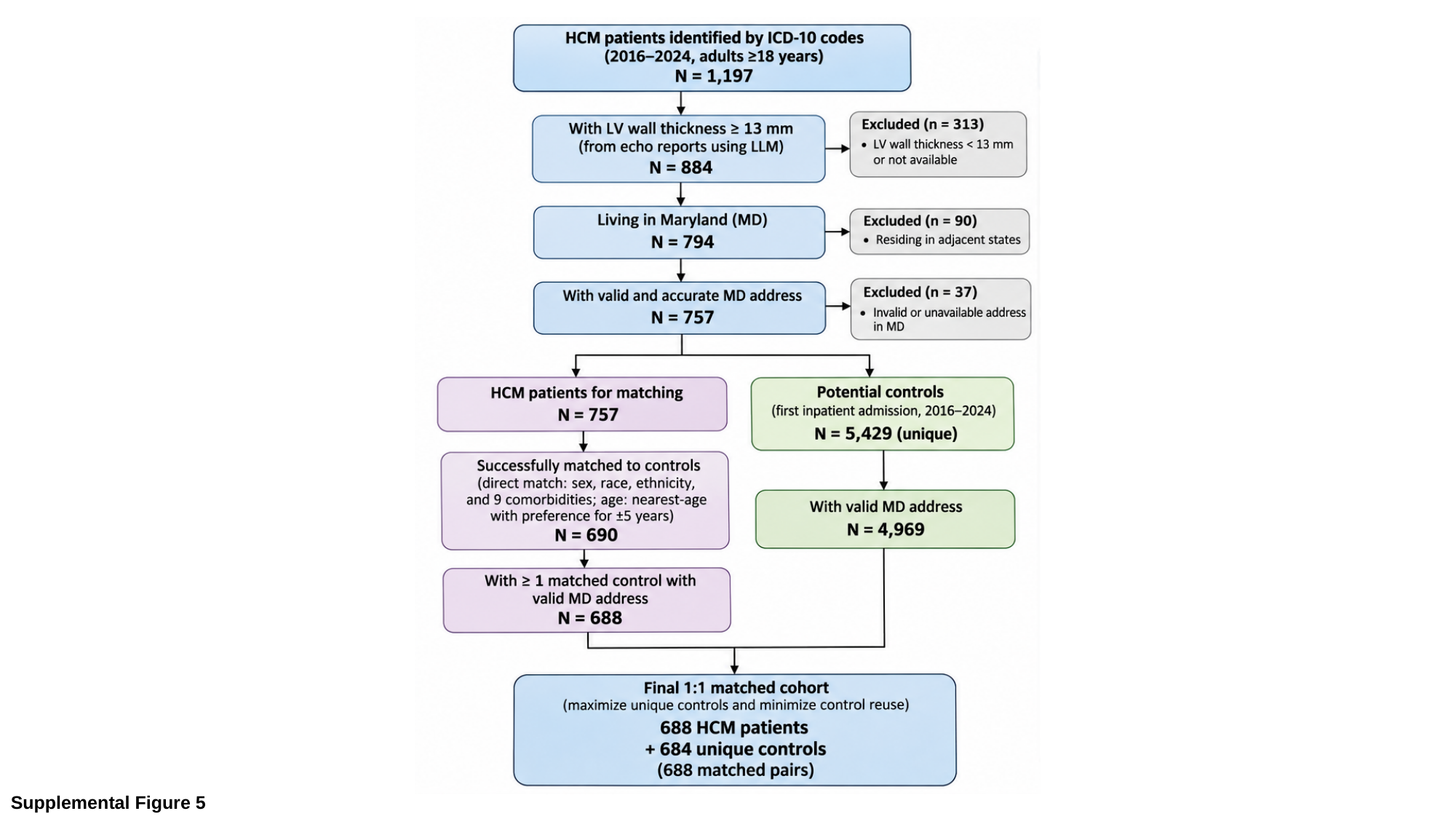

Supplemental Figure 5

### Slide 6
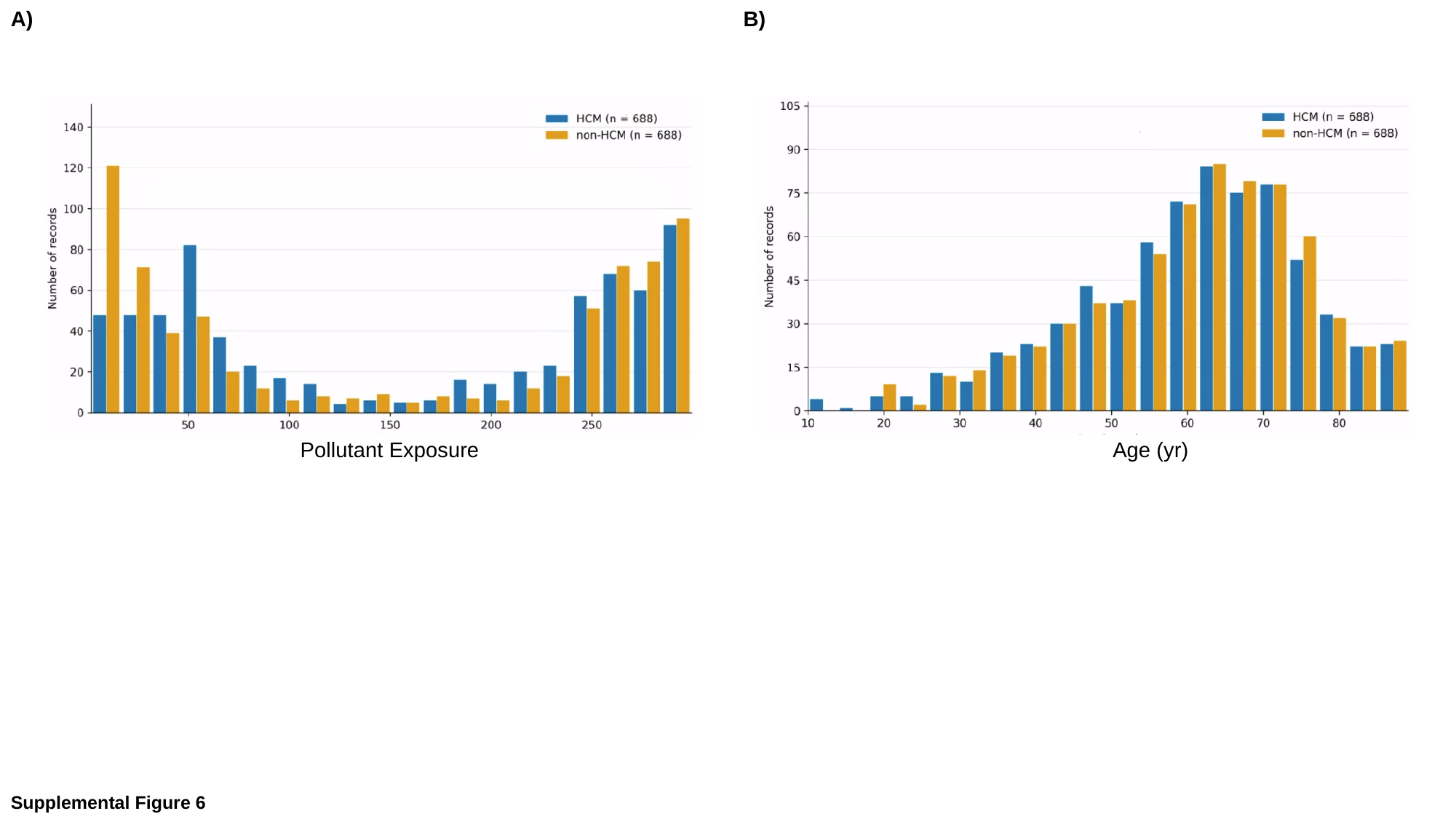

A)
B)
Age (yr)
Pollutant Exposure
Supplemental Figure 6

### Slide 7
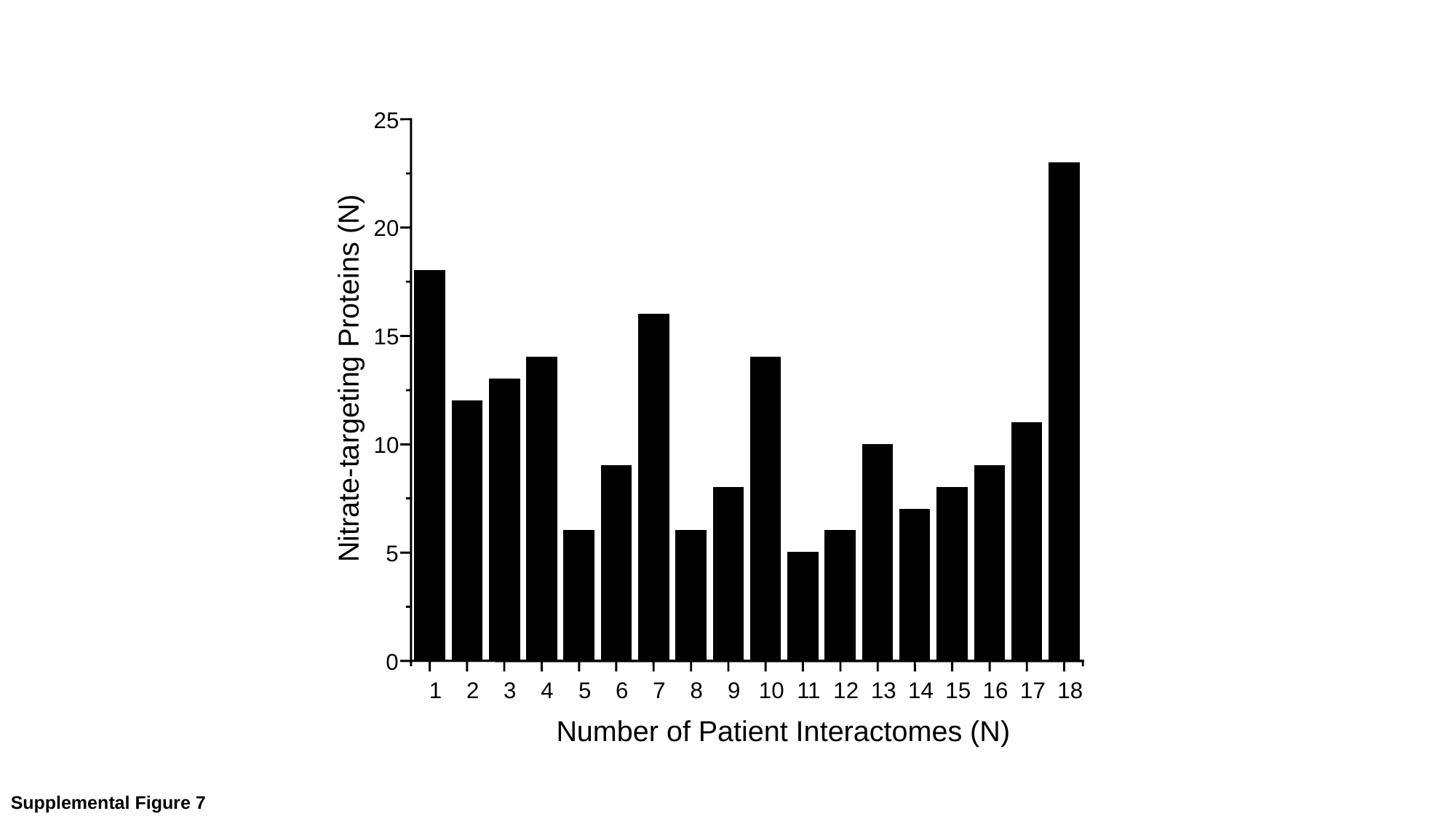

25
20
15
Nitrate-targeting Proteins (N)
10
5
0
1
2
3
4
5
6
7
8
9
10
11
12
13
14
15
16
17
18
Number of Patient Interactomes (N)
Supplemental Figure 7

### Slide 8
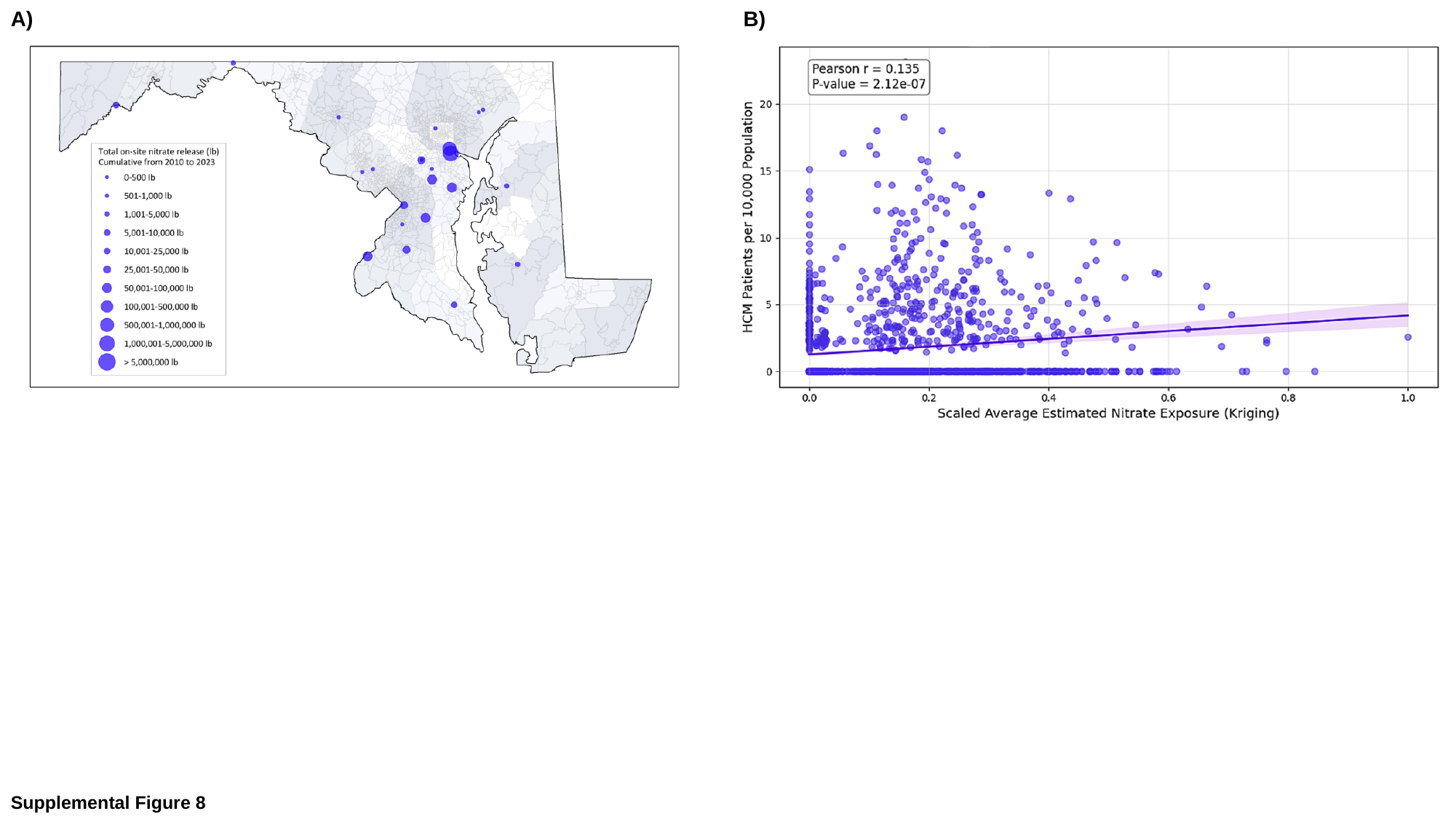

A)
B)
Supplemental Figure 8
