## Supplementary Materials for "The Association Between Pollution and Hypertrophic Cardiomyopathy Prevalence"

**Supplementary Methods**

Medication profile of HCM patients. All outpatient medications across a time period spanning 6 months before through 6 months following the index date of HCM diagnosis were extracted for analysis. These criteria were used to avoid including drugs that were prescribed for temporary indications and, thus, less likely to be pertinent to ambulatory HCM clinical care. A series of steps were then undertaken to validate the quality of the prescription outputs. First, dosing frequency was quantitated by extracting information from the prescribing instructions and assigning a corresponding value such that “take 2 times daily” was calculated as frequency=2, and so forth. Next, total medication supply (in days) was determined by the formula: (quantity*refill + quantity)/frequency. For example, 60 tablet prescription with 2 refills taken once daily corresponds to: (60*2+60)/1=180 days. If the total supply ≥180 days, the patient was considered adherent to a medication for at least 6 months. Modifications to this approach using a reasonable imputation algorithm were used if individual parameters required for medication reconciliation were unavailable.

Control diseases. We selected three familial diseases as controls to assess the specificity of our findings associating pollution exposure to HCM prevalence: sickle cell disease, adult polycystic kidney disease, and cystic fibrosis. The approach to identifying patients with these diseases in the UMMS EHR was as follows:

*Sickle cell disease:* We used the International Classification of Diseases, Tenth Revision (ICD-10) code D57 (i.e., all fracture codes in the D57 family) to identify patients aged 18 years or older with an established diagnosis between 01/01/2016 and 12/31/2024. In total, we identified 2,613 patients. Of these, 2,286 resided in Maryland, and 2,091 met both criteria of living in Maryland and having a valid address.

*Adult polycystic kidney disease:* We used the ICD-10 code Q61.2 *(*i.e., all fracture codes in the Q61.2 family) to identify patients aged 18 years or older with an established diagnosis of adult polycystic kidney disease between 01/01/2016 and 12/31/2024. In total, we identified 1,040 patients. Of these, 803 resided in Maryland, and 766 met both criteria of living in Maryland and having a valid address.

*Cystic fibrosis*: We used all of the ICD-10 fracture codes in the E84 family to identify patients aged 18 years or older with an established diagnosis of Cystic Fibrosis disease between 01/01/2016 and 12/31/2024. In total, we identified 271 patients. Of these, 231 resided in Maryland, and 221 met both criteria of living in Maryland and having a valid address.

Geographic definitions. A census tract is considered rural if the population-weighted centroid of that tract is in an area with a population of less than 2,500; all other tracts are considered urban.^1^

Determining the duration of residence for patients. The residential address registered in the EHR was accessed for each patient between 2016-2024 and mapped to the corresponding Maryland census tract. The index census tract was the census tract of the patient residence as of 12/31/2024. We then compiled the duration of residence time beginning with the earliest registered address in the index census tract until either (i) the patient moved out of that census tract or (ii) the end of the study (12/31/2024) if the patient did not move out of the census tract.

Compiling pathways related to hydrochloric acid, sulfuric acid, and nitrate exposure. To examine whether proteins targeted by hydrochloric acid, sulfuric acid, or nitrate were enriched in HCM patient networks,^2^ we compiled two types of gene sets: (1) protein sets derived from compound–protein binding interactions, and (2) gene sets derived from compound-induced differential expression in transcriptomic data. We extracted compound-binding proteins of the three compounds from 9 databases BindingDB, ChEMBL, Comparative Toxicogenomics Database, DrugBank, DrugCentral, Drug Target Commons, Open Targets Platform, PubChem, and STITCH using the python tool CPIExtract.^3^ In total, we identified 363 proteins interacting with nitrate (347 present in the human interactome), 8 proteins interacting with HCl (7 present in the human interactome), and 7 proteins interacting H₂SO₄ (all present in the human interactome).

There are no direct studies examining the effects of nitrate, HCl, or H_2_SO_4_ treatment on cardiac tissue. Instead, existing literature provides omics data on how extracellular nitric oxide and pH influence on various pathways. We extracted 25 genes in the heart of a rat model that were found to change significantly in response to nitroglycerin treatment,^4^ with 18 corresponding human orthologs identified in the human interactome. In addition, we compiled 54 mouse genes that changed significantly in response to dietary nitrite,^5^ of which 46 human orthologs are present in the human interactome. A study of human lung microvascular endothelial cells reported 1,208 differentially expressed probes (787 unique Entrez genes) regulated by acidosis,^6^ of which 618 are present in the human interactome. Another study identified 1,209 pH-responsive genes in neonatal rat ventricular myocytes,^7^ with 1,062 corresponding human orthologs in the human interactome.

Compiling HCM-causal genes

We compiled a set of 42 HCM-causal genes from major review papers in the field.^8-12^ Gene causality was defined based on published genetic evidence. We acknowledge that the degree of evidence supporting causality varies across genes and that some genes remain controversial. We adopted an inclusive approach and retained all genes that have been reported as HCM-causal in literature.

Statistical Methods. A hypergeometric test was performed to evaluate the enrichment of the abovementioned 7 gene sets in HCM patient networks. The significance of overlap between gene sets and HCM networks was calculated relative to the background, defined as all proteins in the human protein–protein interactome.^13^ Specifically, the hypergeometric distribution of a random variable *X* has the following probability mass function:

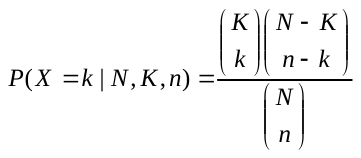

where *N* is the population size, *K* is the number of success states in the population, *n* is the number of samplings without replacement, and *k* is the number of successes in the sampled set. The cumulative probability mass function:

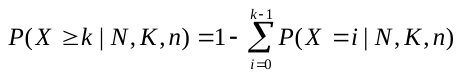

represents the probability (p-value) that the random variable *X* takes a value equal to or larger than *k*. We use this hypergeometric distribution-based statistical test to assess which gene sets are significantly enriched in the HCM patient networks. In this case, *N* is the total number of proteins in the human interactome, *K* is the number of genes in a gene/pathway set, *n* is the size of a HCM network, and *k* is the number of overlapping genes between a gene set and a HCM network. The *P*-value indicates the probability of a random gene set with the same size as the gene/pathway set having *k* proteins overlapping with a HCM network.

**Results**

Echocardiography reports. In total there were N=1,197 unique patients who had an ICD-10 code for HCM and at least one recorded echocardiography within UMMS between 2016-2024. In total there were N=4,468 echocardiography reports. We excluded patients who had a LV dimension of <13mm. We finally analyzed N=884 patients and N=3,724 echocardiography reports. If more than one echocardiography report was available per patient, we chose the highest recorded LV dimension, LVEF, LVEDD, LVOT peak gradient and LA diameter. If multiple ways to describe LVEF were reported, we preferred a 2D measurement over 3D, biplane or pure visual assessment.

Large language model development and validation. We established an iterative development and validation framework using the LLM GPT-4-0125-preview to extract five pre-defined variables from echocardiography reports. The prompts were developed with expert physician manual annotation within the reports. To establish the HCM cohort, we first deployed the LLM only for the LV dimension variable to echocardiography reports (N=4,468). The echocardiography reports with an LV dimension >13mm were further taken into consideration. We then deployed the LLM for all five variables on these remaining echocardiography reports (N=3,724).

The ground truth for subsequent validation was established independently by two scientists in duplicate (K.Z. and P.M.). We then chose 100 random reports for validation, randomly selected to represent each year and hospital in the cohort. We used a 2x2 contingency table for each variable to assess accuracy, precision, recall, and F1 score to evaluate the pipeline performance. We calculated these metrics for every single extracted variable separately. In the manual review process, we flagged each value into 4 categories based on the 2x2 contingency matrix. A true positive was labeled if the variable was reported and correctly extracted. A true negative was reported when the variable was not reported and correctly identified to be missing. A false negative was labeled if the LLM failed to extract a variable that was actually available in the report. False positive was labeled if a variable was extracted that was either not actually present in the report (hallucination) or a wrong, existing variables were extracted. Data were processed within the UMMS secure research environment under IRB approval from the University of Maryland School of Medicine. The pipeline was developed using Python 3.10.12 and statistical analysis was performed using R 3.6.0.

Large language model performance. The overall accuracy and precision were 98.6% and 100%, respectively. Of note, we did not observe any hallucinations. The LLM performance is demonstrated in Supplement Table 1.

| Variables | Years | Analysis | Purpose | Data Collection Period | |
| --- | --- | --- | --- | --- | --- |
|  |  |  |  | Initiation | Completion |
| UMMS EHR patient data extraction | 2016-2024 | Calculate disease prevalence vs. exposure to pollution for HCM, APKD, CF, or sickle cell | -Establish HCM cohort  -Compare pollution exposure to prevalence | 1/1/2016 was the date for patient-level data extraction from the UMMS EHR | 12/31/2024 was the conclusion of the study |
| EPA-registered TRI facilities | 2010-2023 | Calculate the relationship between HCM prevalence vs. exposure to pollution from TRI facilities | To profile the longitudinal trends in pollution release over time, accounting for facilities that began or ceased reporting during the study period. | Avoid sampling bias when profiling overall pollutant release trends from TRI facilities that could occur by restricting exposure data periods to EHR data availability periods (2016-2024) | Data for 2024 were unavailable |
| Total toxic compounds released and reported from TRI facilities | 2010-2023 | -Profile the most abundant toxic compounds from TRI facilities, stratified by water, land, and air methods of release  -Represent geographic distribution of pollution emitted from TRI facilities | Identify candidate pollutants that associate with HCM prevalence | Avoid sampling bias when profiling overall pollutant release trends from TRI facilities that could occur by restricting exposure data periods to EHR data availability periods (2016-2024) | Data for 2024 were unavailable |
| Pollutant compounds released and reported from TRI facilities | 2016-2023 | HCM prevalence vs. exposure to pollutant compounds | Profile the trends in pollution release during the study period, accounting for facilities that began or ceased reporting during the study period. | Focused analysis involving exposure to pollutant compounds released during the study period only | Data for 2024 were unavailable |
| Inorganic nitrate released from TRI facilities | 2016-2023 | HCM prevalence vs. exposure to inorganic nitrate | Focused analysis on association between exposure to inorganic nitrate and HCM prevalence | Focused analysis involving exposure to inorganic nitrate  during the study period | Data for 2024 were unavailable |
| PM2.5 amount | 2016-2021 | HCM prevalence vs. exposure to PM2.5 | Exposure to PM2.5 is used as a control to compounds released from TRI facilities when analyzing exposure to pollutants and HCM prevalence. | Focused analysis involving exposure to PM2.5  during the study period | Data for 2022-2024 were unavailable |

**Supplemental Table 1. Overview of epidemiological analyses in this study.**

UMMS, University of Maryland Medical System; EHR, Electronic Health Record; TRI, toxic release inventory; HCM, hypertrophic cardiomyopathy; APKD, adult polycystic kidney disease; CF, cystic fibrosis; PM2.5, particulate matter with aerodynamic diameter of 2.5 microns

**Supplemental Table 2. Maryland adult population demographics.**

| **Characteristic** | **Maryland Adult Population** |
| --- | --- |
| **Total adult population, N** | 4,815,202 |
| **Age, mean ± SD, years** | 47.80 ± 18.37 |
| **Sex, n (%)** | |
| Male | 2,279,740 (47.34%) |
| Female | 2,535,462 (52.66%) |
| **Race/Ethnicity, n (%)** |  |
| Hispanic or Latino | 492,262 (10.22%) |
| White | 2,401,360 (49.88%) |
| Black or African American | 1,388,741 (28.84%) |
| American Indian and Alaska Native | 9,788 (0.20%) |
| Asian | 332,666 (6.91%) |
| Native Hawaiian and Other Pacific Islander | 2,035 (0.04%) |
| Some Other Race alone | 23,196 (0.48%) |
| Two or more races | 165,154 (3.43%) |
| **Total** | **4,815,202 (100.00%)** |

**Supplemental Table 3: Performance of the Large Language Model Compared to Ground Truth Validation**

| **Variable** | **Available (N)** | **True Positive** | **False Positive** | **False Negative** | **True Negative** | **Accuracy** | **Precision** | **Recall** | **Specificity** | **F1** |
| --- | --- | --- | --- | --- | --- | --- | --- | --- | --- | --- |
| **LVEF** | **100** | 94 | 0 | 0 | 6 | 100.0% | 100.0% | 100.0% | 100.0% | 100.0% |
| **LA Diameter** | **100** | 77 | 0 | 0 | 23 | 100.0% | 100.0% | 100.0% | 100.0% | 100.0% |
| **LVOT** | **100** | 69 | 0 | 3 | 28 | 97.0% | 100.0% | 95.8% | 100.0% | 97.9% |
| **LV dimension** | **100** | 86 | 0 | 1 | 13 | 99.0% | 100.0% | 98.9% | 100.0% | 99.4% |
| **LVEDD** | **100** | 85 | 0 | 3 | 12 | 97.0% | 100.0% | 96.6% | 100.0% | 98.3% |

LVEF, left ventricular ejection fraction; LA, left atrium; LVOT, left ventricular outflow tract gradient; LVEDD, left ventricular end-diastolic dimension

**Supplemental Table 4. Summary of compounds released from Toxics Release Inventory sites.**

| **Class (*n*)** | **Chemicals** |
| --- | --- |
| **Metals and metalloids (13)** | Aluminum, antimony, arsenic, barium, chromium, copper, lead, manganese, mercury, molybdenum trioxide, nickel, vanadium, zinc |
| **Inorganic acids, gases, and salts (11)** | Ammonia, bromine, chlorine, chlorine dioxide, hydrochloric acid, hydrogen fluoride, hydrogen sulfide, nitrate compounds, nitric acid, sodium nitrite, sulfuric acid |
| **Aromatic hydrocarbons (7)** | Benzene, cumene, ethylbenzene, styrene, toluene, 1,2,4‑trimethylbenzene, xylenes |
| **Polycyclic aromatic hydrocarbons (3)** | Benzo[*g,h,i*]perylene, naphthalene, polycyclic aromatic compounds (category) |
| **Halogenated organics (5)** | 1‑Bromopropane, dioxin and dioxin‑like compounds, polychlorinated biphenyls, tetrabromobisphenol A, tris(1,3‑dichloro‑2‑propyl) phosphate |
| **Solvents (11)** | *n*‑Butyl alcohol, cyclohexane, *N*,*N*‑dimethylformamide, 1,4‑dioxane, 2‑ethoxyethanol, ethylene glycol, glycol ethers (category), *n*‑hexane, methanol, methyl isobutyl ketone, *N*‑methyl‑2‑pyrrolidone |
| **Monomers and epoxides (8)** | Acrylamide, acrylic acid, butyl acrylate, ethylene oxide, methyl methacrylate, propylene, propylene oxide, vinyl acetate |
| **Diisocyanates (4)** | Diisocyanates (category), toluene diisocyanate (mixed isomers), toluene‑2,4‑diisocyanate, toluene‑2,6‑diisocyanate |
| **Organic acids and anhydrides (3)** | Formic acid, peracetic acid, phthalic anhydride |
| **Herbicides (2)** | Pendimethalin, trifluralin |
| **Other (5)** | HHCB (galaxolide), nitroglycerin, nonylphenol ethoxylates, phenol, triethylamine |

**Supplemental Table 5. The association between HCM prevalence and pollution exposure when accounting for chemical release per facility and after covariate adjustment.**

|  | **HCM** (n=757) | | | | **SCD** (n=2091) | | | | **APKD** (n=766) | | | | **CF** (n=221) | | | |
| --- | --- | --- | --- | --- | --- | --- | --- | --- | --- | --- | --- | --- | --- | --- | --- | --- |
|  | **r** | | **P** | | **r** | | **P** | | **r** | | **P** | | **r** | | **P** | |
| **Pearson Correlation** | 0.054 | | 0.038 | | 0.041 | | 0.120 | | 0.040 | | 0.130 | | 0.031 | | 0.235 | |
| **NB Regression** | **Coef** | **SE** | **IRR** | **P** | **Coef** | **SE** | **IRR** | **P** | **Coef** | **SE** | **IRR** | **P** | **Coef** | **SE** | **IRR** | **P** |
| Exposure | 1.1491 | 0.46 | 3.1554 | 0.013 |  |  |  |  |  |  |  |  |  |  |  |  |
| Alpha | 1.51 | 0.18 | N/A | <0.001 |  |  |  |  |  |  |  |  |  |  |  |  |
| Exposure | 1.1827 | 0.46 | 3.2632 | 0.010 |  |  |  |  |  |  |  |  |  |  |  |  |
| Socioeconomic status | - | - | - | 0.147 |  |  |  |  |  |  |  |  |  |  |  |  |
| Alpha | 1.49 | 0.17 | N/A | <0.001 |  |  |  |  |  |  |  |  |  |  |  |  |
| Exposure | 1.1571 | 0.46 | 3.1807 | 0.012 |  |  |  |  |  |  |  |  |  |  |  |  |
| Household characteristics | - | - | - | 0.926 |  |  |  |  |  |  |  |  |  |  |  |  |
| Alpha | 1.51 | 0.18 | N/A | <0.001 |  |  |  |  |  |  |  |  |  |  |  |  |
| Exposure | 1.1831 | 0.46 | 3.2643 | 0.01 |  |  |  |  |  |  |  |  |  |  |  |  |
| Housing/Transportation | - | - | - | 0.466 |  |  |  |  |  |  |  |  |  |  |  |  |
| Alpha | 1.50 | 0.18 | N/A | <0.001 |  |  |  |  |  |  |  |  |  |  |  |  |
| Exposure | 1.1779 | 0.46 | 3.2477 | 0.010 |  |  |  |  |  |  |  |  |  |  |  |  |
| Overall SVI | - | - | - | 0.144 |  |  |  |  |  |  |  |  |  |  |  |  |
| Alpha | 1.49 | 0.18 | N/A | <0.001 |  |  |  |  |  |  |  |  |  |  |  |  |

The Pearson correlation coefficient was calculated for the relationship between pollution exposure and hypertrophic cardiomyopathy (HCM) as well as sickle cell disease (SCD) and adult polycystic kidney disease (APKD), which are autosomal dominant and autosomal recessive cardiovascular disease controls. If a significant correlation was observed, negative binomial (NB) regression was performed to determine if social vulnerability parameters affect disease prevalence estimates reported as a dispersion parameter (alpha). SE, standard error; IRR, incident rate ratio; SVI, social vulnerability index.

**Supplemental Table 6. HCM patients and matched control observations.**

| Variable | HCM  (N= 688) | Matched controls  (N=688) | SMD | P-value |
| --- | --- | --- | --- | --- |
| Age (years) | 60.65 ± 15.20 | 61.18 ± 14.86 | 0.035 | 0.054 |
| Hypertension | 423 (61.5%) | 423 (61.5%) | 0.000 | 1.000 |
| Hyperlipidemia | 334 (48.5%) | 334 (48.5%) | 0.000 | 1.000 |
| Atherosclerosis | 153 (22.2%) | 153 (22.2%) | 0.000 | 1.000 |
| GERD | 153 (22.2%) | 153 (22.2%) | 0.000 | 1.000 |
| Chest pain | 170 (24.7%) | 170 (24.7%) | 0.000 | 1.000 |
| Obstructive sleep apnea | 101 (14.7%) | 101 (14.7%) | 0.000 | 1.000 |
| Obesity | 156 (22.7%) | 156 (22.7%) | 0.000 | 1.000 |
| Dyspnea | 146 (21.2%) | 146 (21.2%) | 0.000 | 1.000 |
| COVID-19 | 62 (9.0%) | 62 (9.0%) | 0.000 | 1.000 |
| Sex | | | | |
| Female | 368 (53.5%) | 368 (53.5%) | 0.000 | 1.000 |
| Male | 320 (46.5%) | 320 (46.5%) | 0.000 | 1.000 |
| Race | | | | |
| Asian | 13 (1.9%) | 13 (1.9%) | 0.000 | 1.000 |
| Black or African American | 213 (31.0%) | 213 (31.0%) | 0.000 | 1.000 |
| Declined to Answer | 2 (0.3%) | 2 (0.3%) | 0.000 | 1.000 |
| Other | 14 (2.0%) | 14 (2.0%) | 0.000 | 1.000 |
| Unknown | 1 (0.1%) | 1 (0.1%) | 0.000 | 1.000 |
| White | 445 (64.7%) | 445 (64.7%) | 0.000 | 1.000 |
| Ethnicity | | | | |
| Declined to Answer | 1 (0.1%) | 1 (0.1%) | 0.000 | 1.000 |
| Hispanic or Latino | 5 (0.7%) | 5 (0.7%) | 0.000 | 1.000 |
| Not Hispanic or Latino | 680 (98.8%) | 680 (98.8%) | 0.000 | 1.000 |
| Unknown | 2 (0.3%) | 2 (0.3%) | 0.000 | 1.000 |

Values are mean ± SD or n (%). SMD, standardized mean difference. There were 688 unique HCM patients, 684 unique control patients, and 688 matched sets (one HCM and one control observation per set). Reused controls are counted once per matched set; the paired age test does not account for reuse of control patients. SMDs are preferred for assessing matching balance.

**Supplemental Table 7. Demographic data for each group in the matched cohort analysis.**

|  | HCM | Non-HCM Controls |
| --- | --- | --- |
| Records | 688 | 688 |
| Distinct patients | 688 | 684 |
| Exposure mean (SD) | 159.8 (107.7) | 151.7 (117.2) |
| Exposure median (IQR) | 186.5 (50.1 to 263.6) | 159.6 (24.4 to 268.0) |
| Exposure minimum to maximum | 3.09 to 299.3 | 1.97 to 299.5 |
| Age in years mean (SD) | 60.7 (15.2) | 61.2 (14.9) |
| Age in years median (IQR) | 63.0 (51.0 to 72.0) | 63.0 (52.0 to 72.0) |
| Age in years minimum to maximum | 10.0 to 89.1 | 18.0 to 89.1 |
| Missing exposure or age | 0 | 0 |
| Analysis weight per record | 1 | 1 |

SD, standard deviation; IQR, interquartile range.

**Supplemental Table 8. Proteins targeted by three highly abundant compounds released by TRI facilities in Maryland between 2010-2020**.

| **Compound** | **Data Source** | **Total potential**  **binding proteins (N)** | **N in Human Interactome** |
| --- | --- | --- | --- |
| Nitrate | 9 Databases* | 363 | 347 |
| Hydrochloric acid | 9 Databases | 7 | 7 |
| Hydrogen sulfate | 9 Databases | 8 | 7 |
| Nitroglycerin DEGs | Ref. 4 | 25  (rat genes) | 18  (human orthologs) |
| Nitrite DEGs | Ref. 5 | 54  (murine genes) | 46  (human orthologs) |
| Acidosis DEGs | Ref. 6 | 787** | 618 |
| pH DEGs | Ref. 7 | 1209 | 1062 |

DEG, differentially expressed genes. *BindingDB, ChEMBL, Comparative Toxicogenomics Database, DrugBank, DrugCentral, Drug Target Commons, Open Targets Platform, PubChem, and STITCH. **from a total of 1208 differentially expressed probes reported in the primary reference.

**Supplemental Table 9. Differentially expressed genes (DEG) of compound or pathways.**

|  | **Nitroglycerin-**  **DEGs (N=18)** | | **Nitrite-**  **DEGs (N=46)** | | **Acidosis-**  **DEGs (N=618)** | | **pH-**  **DEGs (N=1062)** | |
| --- | --- | --- | --- | --- | --- | --- | --- | --- |
|  | **Genes (N)** | **P** | **Genes (N)** | **P** | **Genes (N)** | **P** | **Genes (N)** | **P** |
| **HCM1** | 5 | 0.253 | 11 | 0.257 | 133 | 0.074 | 304 | 9.66E-15 |
| **HCM2** | 5 | 0.349 | 14 | 0.106 | 151 | 0.053 | 337 | 2.89E-15 |
| **HCM3** | 3 | 0.705 | 11 | 0.266 | 127 | 0.232 | 304 | 2.89E-14 |
| **HCM4** | 5 | 0.174 | 13 | 0.037 | 123 | 0.024 | 286 | <1.0E-16 |
| **HCM5** | 5 | 0.101 | 7 | 0.489 | 97 | 0.163 | 248 | 1.11E-16 |
| **HCM6** | 4 | 0.351 | 8 | 0.508 | 125 | 0.010 | 273 | 7.33E-15 |
| **HCM7** | 5 | 0.340 | 12 | 0.272 | 146 | 0.102 | 345 | <1.0E-16 |
| **HCM8** | 4 | 0.804 | 19 | 0.045 | 190 | 0.136 | 440 | <1.0E-16 |
| **HCM9** | 4 | 0.394 | 9 | 0.422 | 123 | 0.072 | 277 | 6.92E-13 |
| **HCM10** | 5 | 0.272 | 11 | 0.288 | 139 | 0.044 | 315 | 5.55E-16 |
| **HCM11** | 2 | 0.906 | 10 | 0.465 | 136 | 0.161 | 308 | 2.59E-12 |
| **HCM12** | 5 | 0.295 | 12 | 0.210 | 132 | 0.270 | 328 | <1.0E-16 |
| **HCM13** | 5 | 0.632 | 10 | 0.897 | 187 | 0.253 | 438 | <1.0E-16 |
| **HCM14** | 5 | 0.417 | 13 | 0.266 | 162 | 0.053 | 350 | 1.73E-13 |
| **HCM15** | 5 | 0.613 | 14 | 0.437 | 192 | 0.078 | 436 | <1.0E-16 |
| **HCM16** | 6 | 0.205 | 14 | 0.138 | 160 | 0.028 | 368 | <1.0E-16 |
| **HCM17** | 5 | 0.389 | 11 | 0.478 | 136 | 0.677 | 343 | 7.70E-14 |
| **HCM18** | 4 | 0.635 | 10 | 0.657 | 150 | 0.305 | 360 | 2.22E-16 |

HCM refers to the individualized interactome for hypertrophic cardiomyopathy patients (N=18). The P value indicates if DEGs were enriched significantly in the individualized networks.

**Supplemental Figure Legends**

**Supplemental Figure 1**. **Study design.** **(A)** The epidemiological phase of the study involved building the cohort from the UMMS Electronic Health Record using International Classification Diagnostic (ICD)-10 codes for HCM and LV septal dimension measured in diastole extracted from individual patient echocardiography reports using a custom-built large language model (LLM). Additional LLMs were used to summarize other echocardiographic and clinical parameters for the HCM cohort. Patient residence and EPA-regulated Toxics Release Inventory (TRI) facilities were geocoded and mapped to the corresponding Maryland census tract, which was used to correlate the association between HCM prevalence and pollution exposure. Data on the most highly abundant compounds released from the TRI facilities between 2010-2020 were compiled using publicly available data. HCl, hydrochloric acid; H_2_SO_4_, sulfuric acid; iNO_3_^-^, inorganic nitrate. **(B)** A library of proteins known to interact with HCl, H_2_SO_4_, and iNO_3_^-^ was assembled using various publicly available databases. The enrichment of N=18 HCM individualized interactomes (derived from myectomy specimens in a Boston, MA validation cohort) for these proteins was analyzed by hypergeometric testing. **(C)** The protein product of HCM-causing genes and proteins known to interact with iNO_3_^-^ were mapped to the consolidated human interactome to identify the potential interaction of functionally relevant molecular pathways. Methods from ref. 13.

**Supplemental Figure 2.** **The relationship between HCM prevalence and exposure across varying radii.** The radial basis function (RBF) kernel was developed for exposure to pollution sites across Maryland census tracts. Joint optimization of the facility radius and RBF kernel length scale identified optimal values of 35 km and 30 km (red box), yielding a maximum correlation with HCM prevalence at census tract (r = 0.2124). Statistical significance was confirmed through 5000 permutations.

**Supplemental Figure 3.** **Toxics Release Inventory emission trends in Maryland. (A)** Temporal trends in total toxic compound emission by Toxics Release Inventory (TRI) sites were compiled from Environmental Protection Agency data and stratified by dissemination method. **(B)** The aggregate quantity for all emitted toxic compounds from TRI facilities between 2010-2023 is presented by census tract.

**Supplemental Figure 4. County map of Maryland.**

**Supplementary Figure 5. Assembling the HCM cohort for the case-matched cohort analysis.**

**Supplemental Figure 6. Age and exposure distribution for patients with HCM and non-HCM controls in the matched cohort analysis.** A matched cohort analysis was performed to determine the odds of an HCM diagnosis based on exposure to pollution. A total of 688 HCM and non-HCM matched pairs were identified from the UMMS Electronic Health Record. The distribution of the cohort for (A) age and (B) exposure to pollution is presented stratified by HCM and non-HCM diagnosis.

**Supplemental Figure 7. Distribution of inorganic nitrate interacting proteins and frequency across the 18 HCM interactomes.**

**Supplemental Figure 8. The association between inorganic nitrate exposure and HCM prevalence in Maryland. (A)** The total amount of inorganic nitrate released between 2010-2023 from Federally regulated pollution facilities is presented. (**B**) The estimated nitrate exposure was calculated based on the average quantity of nitrate released from Maryland pollution facilities between 2016-2023 and correlated with HCM prevalence normalized to the census tract level using the grid-spatial point process method.
